# UFA-EpiTree: Ultra-fast, accurate construction and updating of total-variant genomic epidemiology trees

**DOI:** 10.64898/2026.12.28.26371636

**Authors:** Jianing Yang, Jianwei Zhang, Junwei Zhu, Dalang Yu, Zhenwang Li, Bixia Tang, Yunchao Ling, Yining Yin, Ziqian Hao, Zhonghui Weng, Guoqing Zhang, Wenming Zhao, Haipeng Li

## Abstract

The unprecedented accumulation of SARS-CoV-2 genomic sequences is fundamental for epidemiologic studies that rely on the viral evolutionary tree. However, constructing the accurate evolutionary tree at this pandemic scale remains challenging. Here, we present the UFA-EpiTree framework, an ultra-fast and accurate approach for constructing and continuously updating mutation-annotated time trees containing millions to billions of strains. Central to this framework is an efficient marker and parsing system that quantifies mutational differences (including single-nucleotide variations, insertions, and deletions) between sequences or between a sequence and an existing tree node. We demonstrated that the integration of total-variants improves the accuracy of phylogenetic trees. Across simulated datasets with varying indel intensities, UFA-EpiTree consistently reconstructed phylogenies closer to the ground truth than existing methods, with its advantage being most pronounced when indels were present. Spatiotemporal metadata is also helpful in resolving phylogenetic uncertainty. Moreover, the UFA-EpiTree required fewer mutations to explain the evolution of SARS-CoV-2 and yielded higher temporal likelihoods than the UShER tree, one of the standard methods for constructing global SARS-CoV-2 phylogeny. We also found that SARS-CoV-2 is increasing its evolutionary space by expanding insertions. Overall, the UFA-EpiTree framework provides a scalable and biologically informed foundation for genomic surveillance of rapidly evolving pathogens and future outbreaks.

## Introduction

Since the outbreak of SARS-CoV-2 in late 2019, tens of millions of viral genomes have been sequenced^1^. Conventional phylogenetic tools and analytical workflows are no longer adequate for such fast accumulating large-scale datasets^2^. Even recent Bayesian reformulations that scale exact inference to 100,000 sequences remain far from million-scale^3^. Although down-sampling strategy presents a potential workaround^4,5^, the sample selection process is laborious and susceptible to sampling bias. Moreover, down-sampled data fail to capture the global evolutionary landscape of the virus, which is crucial for monitoring emerging variants^6,7^. Such pandemic surveillance requires rapid full-data integration and real-time analysis. Conventional full-data integration involves aligning all sequences to generate a multiple-sequence alignment (MSA), followed by tree construction. However, this paradigm is not suitable to the scale and dynamic nature of SARS-CoV-2 data because million-scale sequences are continuously updated. The recurrent alignment and tree construction for each new dataset is computationally expensive and involves substantial redundant calculation. Therefore, a genomic epidemiology framework for constructing and updating trees from large-scale, rapidly evolving data is urgently needed.

These emerging demands have renewed interest in phylogenetic placement methods^8,9^ that were primarily designed for microbial community profiling. Their reference trees are typically bifurcating and constructed from short sequences of diverse bacterial species—a scenario markedly different from that of SARS-CoV-2. Although placement methods tailored for SARS-CoV-2 have been developed, including UShER^2^ and MAPLE^10^, they rely exclusively on single-nucleotide variation (SNV) information. This represents a limitation because insertions and deletions (indels) constitute another critical class of mutations influencing SARS-CoV-2 evolution^11,12^. For example, the spike-protein deletion ΔH69/V70 has been associated with enhanced viral infectivity^13^, whereas ΔY144 reduces viral recognition by neutralizing antibodies^14,15^. A noncoding deletion also causes a Kozak site change related to the high transmissibility of Alpha and Delta variants of concerns^12^. Additionally, the presence of low genetic divergence among SARS-CoV-2 genomes makes phylogenetic relationships difficult to resolve using SNV information alone^16^. Therefore, a new approach is needed to integrate both SNV and indel mutations and to improve the construction accuracy of SARS-CoV-2 phylogeny.

In this study, we developed an ultra-fast, accurate total-variant genomic epidemiology tree (UFA-EpiTree), an efficient computational framework for constructing mutation-annotated time trees from millions to billions of sequences. Its mutation annotations, time-calibrated nodes, and associated epidemiological metadata are all important for the downstream epidemiology analysis. Applied to SARS-CoV-2 genomic data, the framework builds and continuously updates a global SARS-CoV-2 time tree, hereafter also referred to as the UFA-EpiTree. At its core, the framework relies on a parsing system built around two data structures, variation states and mutations, which enable efficient bidirectional conversion between them. This design allows all types of variations to be integrated for large-scale data processing. To support real-time updates essential for epidemiological surveillance, a phylogenetic placement algorithm was implemented. We further demonstrated that the integrating SNVs and indels significantly improves the accuracy of tree construction, and that incorporating epidemiological information of sampled strains yields additional gains. All these methods operated on multi-MSA files, thereby addressing the computational bottleneck of aligning ultra-large datasets. The frequently updated UFA-EpiTree can be freely downloaded or viewed via the CGB 2.0^17^, an interactive framework designed for visualizing and exploring UFA-EpiTrees (https://ngdc.cncb.ac.cn/cgb/). Overall, the combination of UFA-EpiTree and the CGB bridges large-scale phylogenetic reconstruction and accessible data exploration, facilitating real-time genomic surveillance and downstream epidemiological analyses.

## Results

### Overview of the UFA-EpiTree construction pipeline

We developed UFA-EpiTree to address the growing challenges in constructing large-scale viral mutation-annotated time trees (Fig. 1). By introducing a highly efficient marker and parsing system (Supplementary Figs. 1 and 2), our framework fully incorporates SNVs and indels throughout the entire process because the full spectrum of genetic variation may increase the inference accuracy of tree. To overcome the computational bottleneck of aligning continuously expanding datasets, we implemented a de novo tree construction method that operates directly on multiple MSA files. Subsequently, molecular clock-based time inference and mutation annotation along branches was performed, producing a mutation-annotated time tree. We further developed a parsimony-based placement strategy that integrates newly sequenced strains into the existing tree without requiring global realignment or tree reconstruction. When multiple trees were equally parsimonious, collection time and geographic origin of the newly added strain was considered to resolve phylogenetic uncertainty and identify the most biologically plausible tree. The frequent tree updates and data review was developed as an automated pipeline. Overall, the mutation-annotated time tree facilitates downstream evolutionary and epidemiological analyses.

**Fig. 1.**
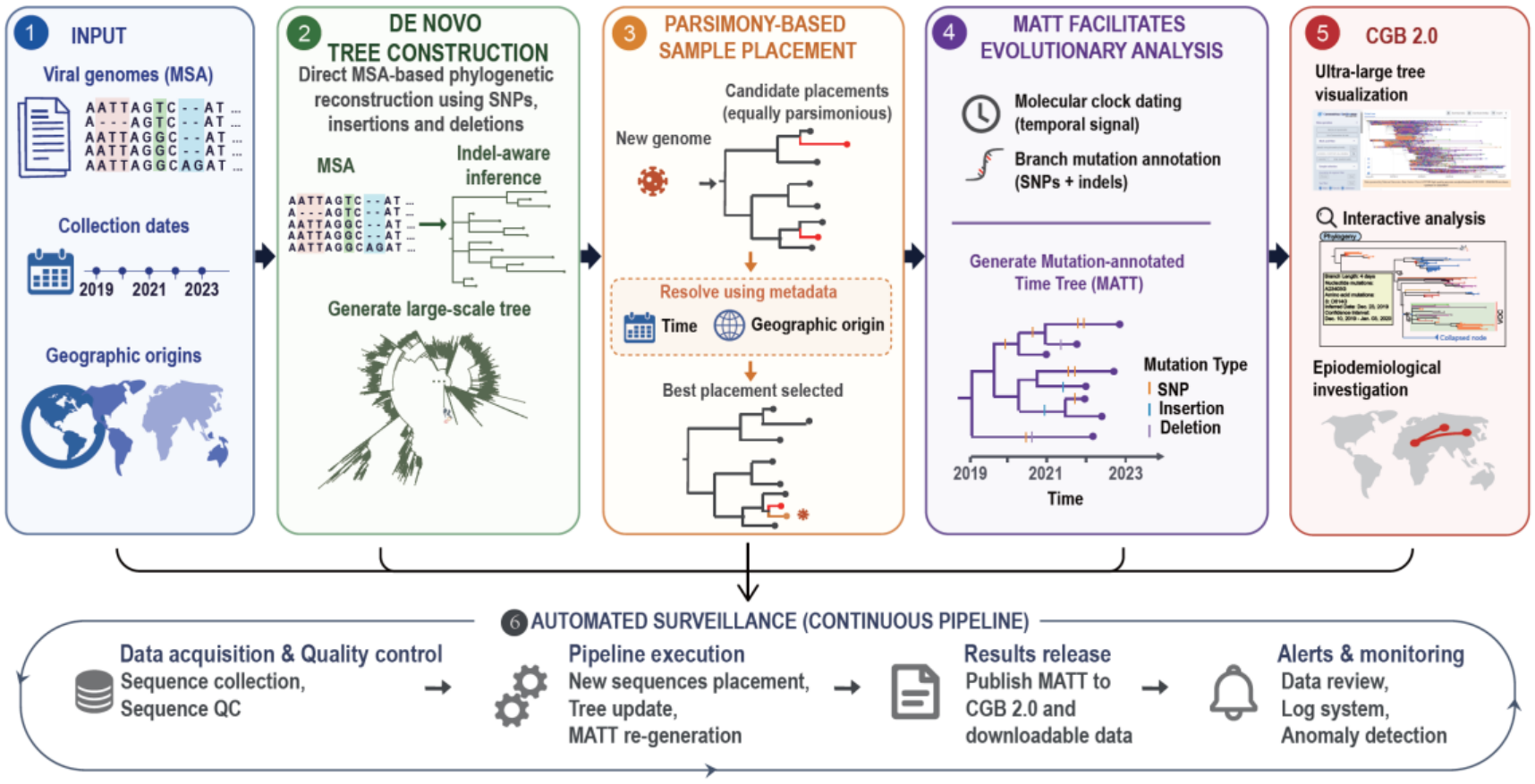
Overview of the UFA-EpiTree construction and analysis pipeline. The pipeline integrates indel-aware *de novo* phylogenetic tree construction directly from MSAs, followed by parsimony-based placement of newly sequenced samples onto the existing phylogenetic tree. When multiple equally parsimonious placements are identified, collection date and geographic origin are incorporated as spatiotemporal metadata to resolve ambiguous placements. The resulting phylogenetic tree is subsequently subjected to molecular clock dating and branch mutation annotation to generate a mutation-annotated time tree. The workflow is supported by an automated surveillance system and visualized through the CGB 2.0 interactive platform for large-scale phylogenetic exploration and epidemiological investigation.

**Fig. 2.**
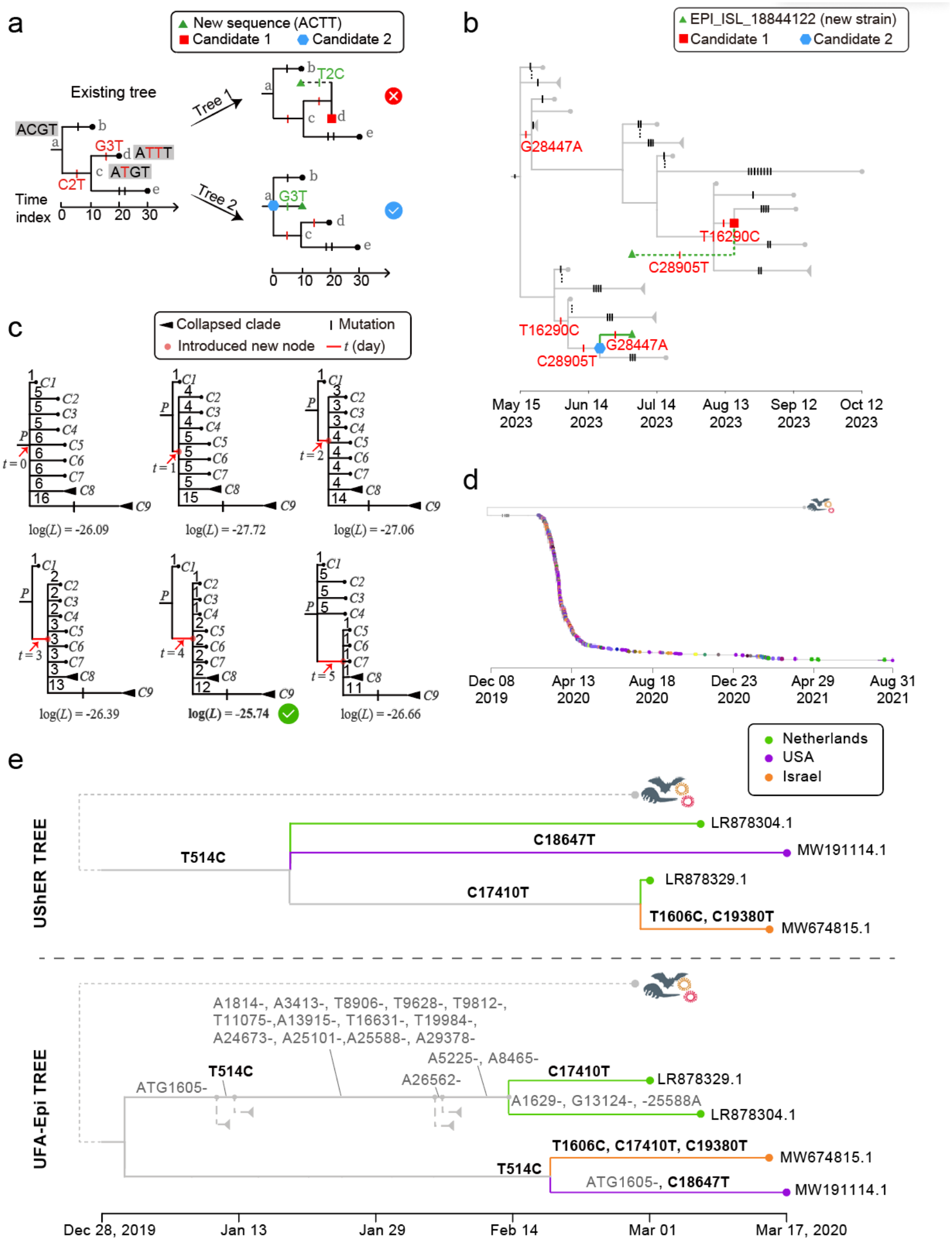
Resolving phylogenetic uncertainty with spatiotemporal metadata and indels. (a)Schematic diagram of using temporal consistency to resolve phylogenetic uncertainty. The existing time-calibrated tree is shown on the left. Nodes are labeled a–e, and branch lengths represent elapsed time from the root (time index = 0). Five mutations are indicated by notches along the branches and two are marked with text. Each mutation label corresponds to the specific nucleotide change highlighted in the shaded boxes showing sequences adjacent to each node. The two equally parsimonious trees are obtained after adding a new sequence. Two different new mutations (T2C and G3T) are inferred, resulting in a recurrent mutation in each case. The first candidate tree yields a negative branch length, and introduces a temporal inconsistency, and is therefore rejected. The second candidate tree maintains chronological consistency and is selected. (b)Example of using temporal consistency to resolve phylogenetic uncertainty. The new strain (EPI_ISL_18844122) is indicated by a solid triangle. Two internal nodes serve as equally parsimonious candidates. The dashed line indicates the negative branch length from the new strain to Candidate 1 (red solid square). It contradicts the timeline since the new strain’s collection date (2023-07-03) precedes its inferred ancestor (2023-08-17), and is therefore rejected. In contrast, the branch connecting to Candidate 2 (blue solid hexagon) maintains chronological consistency along the time axis and is selected. (c)Resolving polytomies for sequence-identical strains. One non-mutated internal node is introduced and highlighted with a red circle, the length of which is to be inferred ( *t* ). Numbers on branches indicate the temporal branch lengths, conditional on *t*. Six different topological configurations are enumerated to search for the maximum log-likelihood in this example case. The maximum log-likelihood is obtained when *t* = 4. (d)Mutation-annotated time tree for all samples sharing identical genomic sequences with the node CGB35.120 (carrying mutations C241T, C3037T, C14408T, and A23403G) in the UFA-EpiTree. (e)Importance of integration SNVs and indels in SARS-CoV-2 phylogenetic tree construction. The upper panel displays an UShER subtree containing four strains (LR878329.1, LR878304.1, MW674815.1, MW191114.1). The lower panel shows the corresponding subtree in UFA-EpiTree, reconstructed by integrating SVNs and indels. T514C and C17410T were found to be recurrent. Four extra-subclades are collapsed, shown as gray dashed lines and triangles, to support the orders of mutations. Other subclades are not shown, and the complete affected lineages are shown in Supplementary Fig. 5.

### Integration of spatiotemporal metadata improves phylogenetic tree accuracy

A severe challenge in constructing large-scale viral trees is phylogenetic uncertainty because low sequence divergence often causes multiple trees to be equally optimal^16^. To resolve this phylogenetic uncertainty when constructing UFA-EpiTree, we propose that phylogenetic reconstruction of a virus such as SARS-CoV-2 should not rely solely on sequence similarity. Consider an existing time-calibrated tree with three leaves and five inferred mutations (Fig. 2a). When a new strain is added, two equally parsimonious trees are obtained, yielding a different newly inferred mutation in each case. One of the parsimonious trees yields a negative branch length for the new strain, as its collection date predates the inferred date of its parent node. The new branch becomes positive only if all internal node dates are re-estimated, which would result in a severe violation of the molecular clock assumption. In contrast, the other parsimonious tree represents a chronologically plausible scenario and should therefore be preferred. Thus, although the maximum parsimony principle alone cannot solve phylogenetic uncertainty, equivalent topologies may be distinguished by incorporating epidemiological information, including sample collection date and geographic origin.

To demonstrate the importance of this strategy, we present a real-world example (Fig. 2b). In this case, a new strain (EPI_ISL_18844122) can be placed into either of two candidate placements, yielding identical parsimony scores. However, temporal metadata indicates that placement at Candidate 1 would cause a negative branch length for the new strain, because its collection date is one and a half months before the inferred date of its parent node. In contrast, the placement at Candidate 2 is chronologically consistent and is therefore selected. This example demonstrates that epidemiological information can effectively resolve phylogenetic uncertainty.

Epidemiological information is also considered when placing samples with identical genomic sequences. In our dataset, 21.6% of the samples have identical genomic sequences that appear at least 10 times. Relying solely on genomic data would cluster such samples into a single polytomy, thereby obscuring potentially meaningful epidemiological relationships (Supplementary Fig. 3a). By incorporating epidemiological information, the resulting time tree becomes more informative, as these samples may cluster according to their spatiotemporal metadata (Supplementary Fig. 3b). If the time interval is sufficiently long, such sequence identity may reflect a pattern potentially associated with cold-chain transmission^18^. Furthermore, the sampling of identical viral sequences from geographically distant locations may indicate transmission events across populations with varied immunological backgrounds^19^.

To address these important issues, we introduced non-mutated internal branches in UFA-EpiTree, the lengths of which were estimated under a maximum likelihood framework (Fig. 2c) derived from TreeTime^20^. We computed the likelihood of each candidate topology and selected the one with the highest likelihood to resolve polytomies. Consequently, in UFA-EpiTree, multiple sequence-identical samples were often not clustered into a polytomy but were instead distributed along non-mutated paths that reflect their underlying temporal and spatial relationships (Fig. 2d). These time-resolved paths may offer critical insights into viral transmission.

To measure the effectiveness of spatiotemporal metadata integration, we randomly selected 10,000 strains and searched for their optimal placement positions in the UFA-EpiTree. We found that temporal information alone resolved phylogenetic uncertainty in 71.23% of cases where multiple parsimony-optimal candidates existed. Geographic metadata further resolved an additional 10.19% of such cases. In total, 81.42% of initially ambiguous candidate sets were reduced to a single candidate after applying both spatiotemporal filters, substantially improving confidence in the construction of the time tree. It is worth noting that not all ambiguous candidate sets necessarily lead to distinct tree topologies. Nevertheless, these results demonstrated the effectiveness of spatiotemporal metadata in resolving phylogenetic uncertainty.

### Incorporation of SNVs and indels improves phylogenetic accuracy

It is common to exclude indels when constructing phylogenetic trees of SARS-CoV-2, for example, the UShER and MAPLE trees^2,10^. However, excluding indels may lead to erroneous tree topologies. For example, the UShER tree inferred a mixed transmission pattern within a clade containing four strains from the Netherlands, the USA, and Israel (Fig. 2e). In contrast, in the UFA-EpiTree, two strains from the USA and Israel (MW191114.1 and MW674815.1) forms a single subclade, while the two Netherlands strains (LR878329.1, LR878304.1) differ from the others by 17 deletions. The topology of UFA-EpiTree was further supported by the mutation map of the four strains relative to the reference genome (Supplementary Fig. 4). Although only four representative strains are shown here, the affected lineages actually encompass 3,096 viral strains, spreading until April 2024 (Supplementary Fig. 5). The incorrect placement of these four strains propagates through the lineage and affects the inferred phylogenetic positions of all downstream strains. Therefore, the exclusion of indels can have a profound impact on viral phylogenetic reconstruction, and we introduced a highly efficient marker system to consider different type of mutations (Supplementary Fig. 1). We recommend incorporating both SNVs and indels, since this provides additional phylogenetic signal and improves the accuracy of tree reconstruction.

### *De novo* mutation-annotated time tree construction from multi-MSA files

Constructing phylogenetic trees of millions or even billions of sequences pose a substantial computational challenge. A primary bottleneck was whether sequence alignment has to be rebuilt together with new sequences and existing ones. To address this, we developed a de novo phylogenetic tree construction strategy that operated directly on multiple MSA files. Our approach was based on the Neighbor-Joining algorithm^21^ because of its computational efficiency. Evolutionary distances between sequences were defined as the number of mutational differences.

To ensure comparability across multi-MSA files, we used the reference genome NC_045512^22^ as a unified coordinate system, as its genomic sequence is identical to that of the most recent common ancestor of SARS-CoV-2^23,24^. We also defined a data structure to record polymorphic sites that differ from the reference (see Methods). By mapping all sequences to the reference, we obtained all variations at each genomic position (Fig. 3a). Consecutive gaps were treated as the indication of a single mutation event (i.e., insertion or deletion). Subsequently, a pairwise distance matrix was computed for each genomic position by assigning a value of 1 to pairs of sequences belonging to different polymorphism categories, and 0 to pairs in the same category. The overall evolutionary distance matrix was then obtained by summing these single-position distance matrices across all genomic positions. This approach enabled the rapid computation of pairwise distances from distributed alignments in multi-MSA files. A parallelized Neighbor-Joining algorithm was then employed for *de novo* phylogenetic tree reconstruction (Fig. 3b). Based on the inferred tree topology, mutations along each branch and the dates of internal nodes were subsequently inferred^20,25^, and a mutation-annotated time tree was generated (Supplementary Fig. 6).

**Fig. 3.**
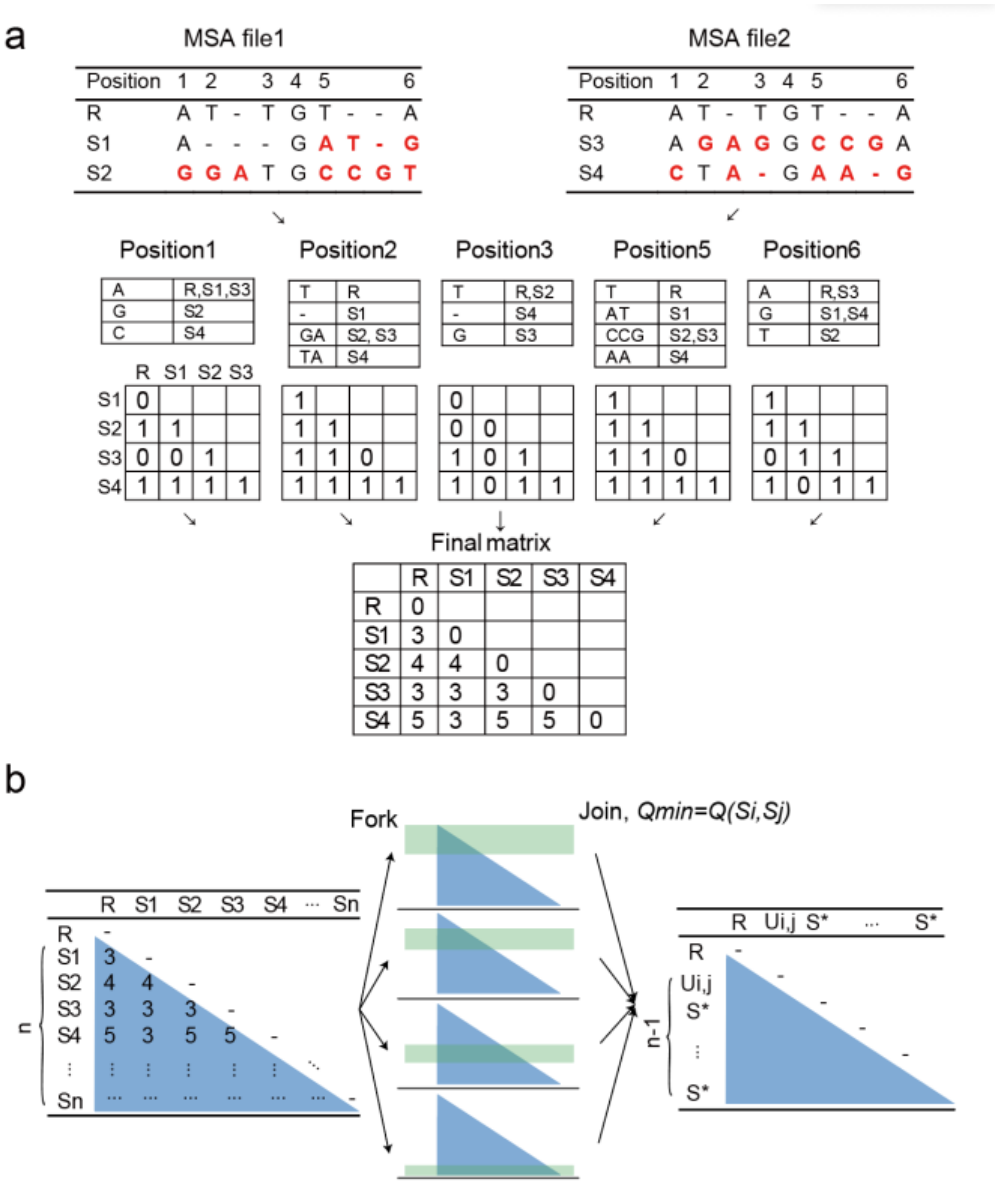
Schematic diagram of de novo phylogenetic tree construction method. (a)Workflow for phylogenetic tree construction from multi-MSA files. The top row shows the two exemplary multiple-sequence alignment (MSA) files that displays the aligned sequences within each file. The mutated nucleotides are bolded and highlighted in red. The second row presents the polymorphism classification table derived for each genomic position. The next row shows the position-specific distance matrices. The bottom row represents the final distance matrix, obtained by summing all position-specific matrices. (b)Parallelized computation of Q-matrix in the Neighbor-Joining algorithm. Each shaded green block represents a segment of the matrix processed by an independent thread. In the current clustering step, the operational taxonomic units (OTUs) *Si* and *Sj* are identified as the pair to be joined.

### Phylogenetic placement in UFA-EpiTree for continuous data integration

An important characteristic of SARS-CoV-2 epidemiological genomic datasets is their rapid and continuous accumulation over time. Given that the existing dataset is already immense in scale while the daily increment remains relatively small, it is computationally prohibitive to reconstruct de novo time trees upon the arrival of new strains. To address this challenge, our framework implemented a phylogenetic placement strategy that incrementally integrated new strains into the existing mutation-annotated time tree.

For each new strain, the sequence was first compared against the reference genome to generate its list of variant states (Fig. 4a). The placement was then evaluated by attaching the new strain to each node in the existing tree. To evaluate each candidate node, we introduced a mutation parsing system (Supplementary Fig. 2) to reconstruct its corresponding variant states list by sequentially applying all mutations along the ancestral path. The number of mismatches between the new sequence and the candidate node was then calculated. After traversing the entire tree, the node with the minimal number of mismatches was selected as the target for placing the new strain. When multiple equally parsimonious placements were identified, spatiotemporal metadata and mutation path information were taken into account to resolve the phylogenetic uncertainty and to determine the final placement. In addition to evaluating candidate nodes, branches containing multiple mutations were further examined by considering intermediate mutational states, allowing for placement at the optimal position within a branch when necessary (Fig. 4b).

**Fig. 4.**
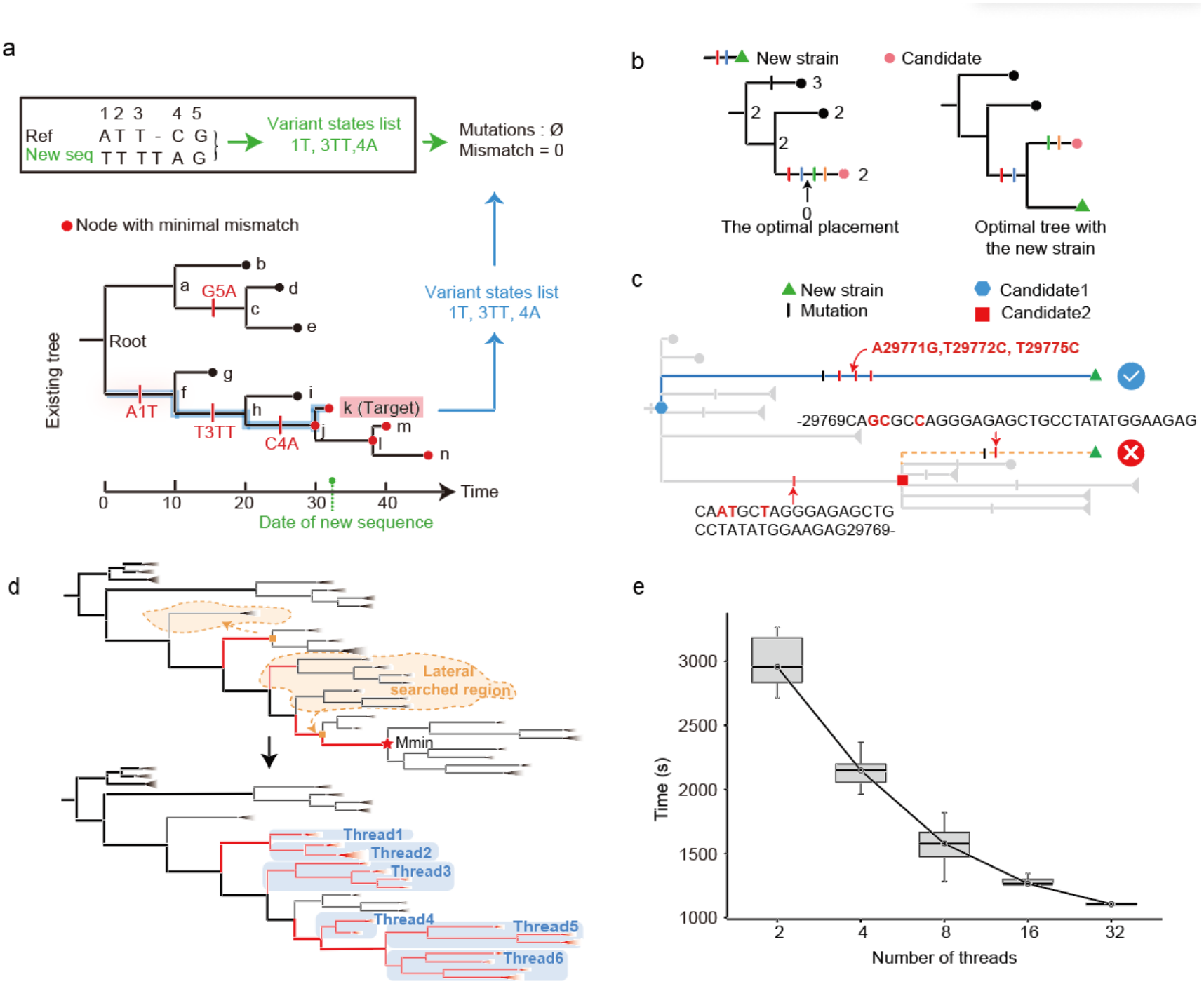
Schematic diagram of phylogenetic placement. (a)An illustration of the placement workflow using a hypothetical new strain and reference. The variant profile of the new strain sequence is first determined relative to the reference sequence, yielding the variant states 1T, 3TT, and 4A. An existing mutation-annotated time tree is shown below. Existing nodes are then compared to the new sequence to find nodes with minimal mismatches. In this case, nodes k, j, l, m and n carry the same variant profile as the new sequence, with A1T, T3TT, and C4A occurring along its ancestral lineage, resulting in zero additional mutations required for placement. Node k is finally selected as the target due to its closest temporal proximity to the new strain, the collection date of which is marked on the time axis. (b)Placement on a node with multiple mutations, illustrated with hypothetical sequences. Notches of different colors indicate different mutations. The mutations of the new sequence are indicated by two colored notches relative to the reference sequence. Numbers adjacent to nodes indicate the mismatches between the node and the new strain. Since the final target node carries four mutations, intermediate states along its branch are evaluated and an intermediate state is found where the mismatch is 0. The tree on the right shows the resulting placement, where the new sequence is attached to the branch at the optimal intermediate position. (c)Example of placement when violations of the maximum parsimony principle were occurred. In this case, the new strain is OU110245.1 (green triangle). Two candidate nodes, (Candidate 1, blue hexagon, CGB406122.407449) and (Candidate 2, red square, CGB471620.471634), were evaluated. The mutations that involved in the parsimony-violating placement are highlighted with red notches and the bolded mutation labels. Other unrelated mutations are marked with black or gray notches. Gray triangles represent collapsed clades. Attaching the new strain to Candidate1 required three distinct SNV mutations, whereas attachment to Candidate2 involves only the insertion of a mutated fragment. Because insertions occur less frequently than SNVs and reversions are even rarer, our method selects the placement without the insertion (Candidate1, indicated by blue solid line) despite its higher parsimony cost, prioritizing biological plausibility over strict parsimony. The rejected alternative (Candidate2) is shown with an orange dashed line. The related alignment between the reference genome and OU110245.1 is shown (Supplementary Fig. 14). (d)Schematic illustration of search acceleration strategies. All sub-clades are collapsed into triangles, with triangle sizes representing clade sizes. The top panel illustrates the selection of candidate clades. Backbone nodes are indicated by thick lines, with the backbone node exhibiting the minimal mismatch marked by a red star. Representative nodes are marked with orange squares. Shaded areas represent the lateral search space associated with each representative node. Nodes within these regions whose mismatch does not exceed M_max_ are highlighted in red. The bottom panel illustrates multi-threaded partitioning and search. Final search clades are highlighted in red, with computational tasks distributed across different threads, indicated by blue regions. (e)Effect of multithreading on the runtime for sample placements. Boxplot shows the execution time required to add 1,000 samples under different number of threads.

Occasionally, the maximum parsimony principle was not appropriate for certain sub-clades. Since UFA-EpiTree contained millions of viral strains, a large deletion and multiple point mutations could occur within the same region on two sister strains independently (e.g., Fig. 4c). In such cases, an incomplete reversion of the large deletion would be incorrectly inferred under the parsimony principle. To guard against this bias, when the parsimony score difference between two candidate placements did not exceed two, we selected the slightly suboptimal tree. This threshold was intentionally conservative, as both indels and indel reversions are rare^25^; therefore, departures from strict parsimony were allowed only when the parsimony penalty was small. The method here was heuristic rather than a full model-based treatment; a likelihood framework with separate indel and SNV rates would be more principled but was computationally impractical at the scale of UFA-EpiTree. Overall, we argued that although relaxing the maximum parsimony principle increases the total number of mutations, it enhanced the biological plausibility of the reconstructed phylogeny.

With the placement criteria established, the remaining challenge was to search the tree efficiently, as exhaustively evaluating every node in a tree of this scale is computationally prohibitive. We therefore exploited the hierarchical structure of the tree to constrain the search. To ensure both placement accuracy and computational efficiency, we developed a landmark-guided heuristic search that incorporates parallel processing (Fig. 4d) and lineage-based subtree pruning (see Methods). Together, these strategies substantially reduced the search space and computational cost. Through the integration of multi-threading, pruning, and code-level optimizations, our framework achieves high efficiency for large-scale phylogenetic updating. Performance tests on a standard server equipped with 8 CPU cores and 100 GiB of RAM showed that placing a new strain into a tree of 6,368,746 samples typically required a median runtime of 1.6 seconds (ranging between 0.3 and 20.3 seconds). The processing speed accelerates as the number of threads increases (Fig. 4e). The consistent runtime observed across diverse clades confirms the robustness and practicality of the method for real-time epidemiological data integration.

### Evidence-driven inference of ambiguous nucleotides

There were about 23.17% strains containing ambiguous nucleotides that could be due to sequencing errors and intra-host variants. When a sample contained ambiguous nucleotides, cautious inference was applied when necessary (see Methods). Since the UFA-EpiTree contained millions of strains, it was nearly impossible to reverse the inference as soon as an ambiguous nucleotide site was inferred. Thus, we only make this inference when there was strong evidence to assign the most parsimonious nucleotide.

### Automated pipeline for updating and maintaining UFA-EpiTree

To ensure the timeliness and correctness of UFA-EpiTree, we established an automated pipeline for updating and maintaining the tree. Regular updates were synchronized with the data integration process of the RCoV19 database^26–29^, which incorporated newly uploaded strains into UFA-EpiTree and estimated the dates of internal nodes. Maintenance procedures were conducted monthly and included comprehensive and computationally intensive tasks, such as tree optimization, strain status revalidation, and the inference of time confidence intervals for internal nodes. All steps were scripted and automated.

Data validation was a critical step in the quality control of UFA-EpiTree, as raw strain information might be modified or withdrawn by submitters. We periodically examined the data across four key aspects: deduplication, clearance, update, and quality improvement. All validation procedures were fully scripted and executed on a quarterly basis. A detailed description of the data review process was provided in the Methods section.

### Benchmarking on simulated and real SARS-CoV-2 datasets

To evaluate the accuracy of UFA-EpiTree, we compared our tree construction method against other approaches, including APE-NJ^30^, maximum-likelihood IQ-TREE^31^, and two pandemic-scale methods, UShER and MAPLE^2,10^. Three datasets were simulated with varying levels of indel intensity: indel-free, low indel-rate, and high indel-rate. Across all benchmarks, our method consistently reconstructed phylogenies that are closer to the ground-truth trees (Fig. 5a), as measured by Robinson-Foulds distances, the number of branch rearrangements required to transform one tree into another^30,32^. Under indel-free condition, our method demonstrated accuracy comparable to that of UShER and superior to that of APE-NJ, IQ-TREE, and MAPLE. Across all indel conditions, the Robinson-Foulds distances between trees built with our method and the ground-truth trees were significantly smaller than those of all the other four methods (*P*-values < 0.001). The advantage of UFA-EpiTree was pronounced when indels occurred.

**Fig. 5.**
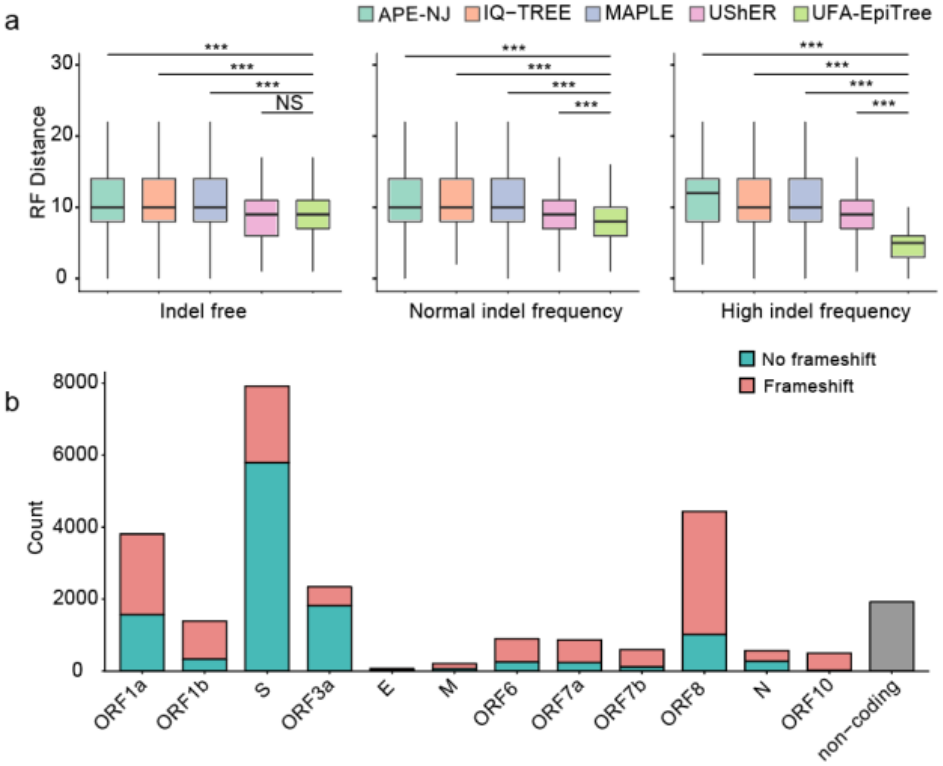
Evaluation and application of indel-aware phylogenetic inference. **(a)**RF distances between inferenced phylogenetic tree and ground-truth tree. Pairwise comparisons between other methods and UFA-EpiTree within each condition were performed using the Wilcoxon rank-sum test. NS, not significant. *** *P*-value < 0.001. **(b)**Distribution of expanding insertion events across SARS-CoV-2 genomic regions. Expanding insertions were categorized for each CDS region.

We then compared UFA-EpiTree with UShER on a real SARS-CoV-2 dataset. To ensure comparability, we extracted two subtrees containing a common set of 1,529,942 strains, one from UFA-EpiTree and the other from UShER. The topological divergence between the two subtrees was assessed using the Robinson-Foulds distance^30^. We found that 320,676 branch rearrangements are required to transform one subtree into the other, thereby indicating a substantial degree of topological dissimilarity between the two trees.

To assess the reliability of the two trees, we compared the parsimony scores of the two subtrees. Because the UShER tree excluded indels and masked mutations suspected to be sequencing errors, we first harmonized the two datasets by removing all indels from the UFA-EpiTree and excluding UShER-masked mutations. Since UFA-EpiTree only considered the genomic range 100-29,800, we also removed mutations beyond this range from the UShER dataset. After making the two subtrees comparable, we found that the filtered UFA-EpiTree contains only 2,121,686 SNVs, whereas the filtered UShER contains 2,124,767 SNVs. This result indicated that the UFA-EpiTree requires 3,081 fewer mutational events than the UShER to explain the same set of sequences. This was achieved even though UFA-EpiTree allows violations of the maximum parsimony principle in certain clades (Fig. 4c), indicating local non-optimality but global optimality. Furthermore, this result suggested that the integration of indels revealed additional viral transmission information, as illustrated in Fig. 2e.

We further compared the temporal-related likelihoods of UFA-EpiTree and UShER following the approach of TreeTime^20^. The overall log-likelihood of each tree was computed as the cumulative product of node-specific likelihoods along all branches. UFA-EpiTree achieved a log-likelihood of -5,211,215.19, substantially higher than that of UShER (-6,856,295.15). Moreover, examination of the node-level log-likelihood distributions revealed that UFA-EpiTree exhibits larger likelihood values across the entire tree compared to UShER (Supplementary Fig. 7). These results demonstrated that UFA-EpiTree exhibits better temporal plausibility of the reconstructed evolutionary history than UShER.

### Increased evolutionary space of SARS-CoV-2 due to expanding insertions

The reference genome length of SARS-CoV-2 is 29,903 nucleotides^22^. Certain insertions increased the evolutionary space of the virus by extending its genome. Thus, we designated such events as expanding insertions. We systematically identified expanding insertions in the UFA-EpiTree. Although expanding insertions accounted for only 0.34% (25,506 / 7,529,255) of all annotated mutations, they were present in 15.44% (983,795 / 6,369,746) of viral strains (Supplementary Table1). We also found that the daily frequency of expanding insertions fluctuated substantially over time (Supplementary Fig. 8), with recent frequencies fluctuating around 85%, highlighting the need for continued investigation into their dynamics.

These expanding insertions exhibited an average length of 6.71 nucleotides, with notable variation across genomic regions: 6.97 nucleotides in coding regions and 3.44 nucleotides in non-coding regions. The majority expanding insertions (23,583/25,506, or 92.46%) occurred within coding regions (Fig. 5b). Nearly half (48.68%) of coding-region expanding insertions exhibited lengths that were multiples of three, indicating that these insertions did not induce frameshifts and might thus give rise to new protein functions without disrupting existing open reading frames. The remaining 1,923 occurred in non-coding regions, where they may introduce novel regulatory elements for transcription and translation^12,33^. These results indicated that expanding insertions are common in the overall mutational landscape and warrant continued attention in genomic surveillance and functional studies.

## Discussion

The genomic surveillance of SARS-CoV-2 created an urgent need for constructing large-scale mutation-annotated time trees that could be updated in near real-time. In this study, we developed a computational framework for constructing and updating UFA-EpiTree, a mutation-annotated time tree, containing millions of samples. Central to this framework is an efficient marker system that rapidly quantifies mutational differences between two sequences or between a sequence and an existing tree node. The marker system supports SNVs, insertions, and deletions, thus the resulting UFA-EpiTree facilitates downstream evolutionary analysis, as exemplified by the systematic identification of expanding insertions and the exploration of transmission among strains with identical genomic sequences.

The high mutation rate of SARS-CoV-2 renders recurrent mutations, offering valuable insights into viral adaptation. It has been found that the causal mutations for the high transmissibility of Alpha, Delta, and Omicron variants of concerns are recurrently emerged^12^. To precisely reveal all recurrent mutations, UFA-EpiTree delivered a mutation-annotated tree with all observed genetic variations that reflects real-world evolutionary paths. This ensures a complete data foundation for downstream epidemiological investigations.

Overall, the proposed framework differs from existing tools such as UShER^2^ (Supplementary Table 2). The most notable distinction lies in the incorporation of SNVs and indels throughout the UFA-EpiTree construction and update workflow, which is essential for the accurate inference for large-scale phylogenetic tree (Figs. 2e and 5a). Furthermore, UFA-EpiTree is time-calibrated and annotated with epidemiological metadata, enabling downstream analyses that require temporal resolution, such as dating mutation emergence and resolving placement uncertainty (Fig. 2b).

While the integration of SNVs and indels improves topological reliability, it introduces additional complexity because the indel rate may differ from that of SNVs^25,34^, and the deletion rate may be higher than the insertion rate^35^. Moreover, mutation rates may vary across viral lineages. For instance, the Omicron variant exhibits a higher mutation rate than the Alpha variant^36^. Currently, UFA-EpiTree employs a uniform global mutation rate for both time inference and sequence placement. Future implementations could benefit from incorporating more realistic, type-aware or lineage-specific mutation models to better reflect underlying biological processes. Overall, these future improvements should enable more precise inference of the dates of internal nodes.

As UFA-EpiTree is a large public dataset, ensuring high data quality is of critical importance. We carefully examined anomalous mutation/date patterns in UFA-EpiTree and checked sequence alignments by eyes when necessary. In certain cases, errors were traced to differences in the nucleotide sequence reported for the same strain across different public databases. For such strains, only one sequence was retained in UFA-EpiTree, selected according to judgement based on sequence state and anomalous mutation count. Nevertheless, resolving these underlying issues remains important and will require joint efforts from data submitters, database providers, and the UFA-EpiTree team. We sincerely appreciate the extensive efforts of data submitters, and advocate for enhanced data verification and synchronized updates across databases to improve phylogenetic accuracy.

Overall, UFA-EpiTree eliminates a critical barrier in pathogen surveillance by substantially reducing the turnaround time from sample collection to the generation of mutation-annotated time trees. Its implementation for SARS-CoV-2 has enabled real-time genomic tracking throughout the pandemic. The UFA-EpiTree can be viewed and analyzed via the CGB 2.0^17^ (https://ngdc.cncb.ac.cn/cgb/). Furthermore, the methodology is broadly applicable beyond SARS-CoV-2, particularly for analyzing large-scale sequence datasets of rapidly evolving pathogens. We therefore anticipate that this framework will facilitate the accurate inference of time trees not only for SARS-CoV-2 but also for future outbreaks caused by other pathogens.

## Methods

### Effectiveness of integrating spatiotemporal metadata in resolving phylogenetic uncertainty

To evaluate the contribution of spatiotemporal metadata in resolving phylogenetic uncertainty, we designed a retrospective benchmarking analysis. We randomly selected 10,000 samples from the UFA-EpiTree as query strains. For each query strain, we performed a simplified placement process that sequentially applied three criteria. 1) The maximum parsimony criterion was applied by finding the minimum number of mutational mismatches between the query strain and candidate nodes after the query strain itself was excluded from the candidate set; 2) the temporal criterion retained candidate nodes with the closest adjusted time to the query strain, where adjusted time was calculated as the original collection date of each candidate node minus the expected time required for the accumulation of their observed mutations; 3) the geographic criterion gave preference to candidate nodes from the same country or region as the query strain. By applying the three criteria, the effectiveness of integrating spatiotemporal metadata was measured in resolving phylogenetic uncertainty.

### Parallelization of the Neighbor-Joining algorithm

To improve computational efficiency, we implemented a multithreaded version for constructing a *de novo* Neighbor-Joining (NJ) tree. The core principle of NJ was to iteratively identify and join pairs of operational taxonomic units that minimize the total branch length of the inferred tree^21^. A critical step in this process was the computation of the pairwise Q-value matrix to identify the pair with the minimal Q-value for joining^37^. For large datasets, this step becomes the primary computational bottleneck. Since the calculation of each Q-value is independent, we parallelized this process using multithreading. Given one reference and *n* combined samples from multiple MSA files, a total of (*n* + 1)*n*/2 comparisons were required. We divided the lower triangular portion of the distance matrix into approximately equal blocks, corresponding to the number of available threads (Fig. 3b). Each thread computed the local minimum Q-value within its assigned block. The global minimum Q-value was then determined by comparing these local minima. This parallelization distributed the computational workload into balanced tasks, significantly enhancing processing efficiency for large datasets.

### Data structures for the inference of UFA-EpiTree

Each viral genome can be represented solely by its differences from the reference genome^22^, as it is identical to that of the most recent common ancestor of SARS-CoV-2^23,24^. We used the reference genome as the coordinate system. We therefore encoded each viral genome using a compact representation termed variation-state which records all genomic variations that differ from the reference genome. Each genomic sequence was then encoded as a list of such variation-states (Supplementary Fig. 6a), substantially reducing storage requirements and improving data parsing efficiency by excluding monomorphic sites. Each variation state comprised three attributes: genomic position, inSituPlace-state, and insertion-state. The inSituPlace-state recorded the nucleotide state at the specified position, while the insertion-state stored the inserted sequence segment relative to the reference at that position. Examples of variation state for SNVs, insertions, and deletions are provided (Supplementary Table 3).

The variation states served as a compressed representation of each sequence. Given the reference genome, the original sequence could be reconstructed from its variation states. When attaching a new sequence to an existing node, the list of mutations (from the existing node to the new sequence) was obtained by comparing two lists of variation states, one for the existing node and the other for the new sequence. The mutation data structure provided a common and unified representation of a single mutational event, comprising three attributes: genomic position, ancestral state, and derived state (Supplementary Table 4). Mutations were classified into three categories: SNV, deletion, and insertion. A SNV referred to a nucleotide substitution at a specific position, a deletion was identified by the loss of reference nucleotides, and an insertion was identified by the gain of novel nucleotides.

### A dual-pointer algorithm to efficiently infer mutations from variation states

When attaching a sequence to an existing node, we needed to rapidly infer mutations from the node to the sequence, based on their variation states. Here, the states of the node represented the ancestral states, and the states of the sequence represented the derived states. Thus, the core task was to identify all mutations between these two lists of variation-states. While performing a single comparison was straightforward, this inference process became a major speed bottleneck, as it was the most frequently called function when constructing and updating UFA-EpiTree.

To achieve efficiency, we developed a dual-pointer algorithm that performs mutation inference through a coordinated traversal of both sorted states lists (Supplementary Fig. 9). The algorithm maintained a pointer for each list, initialized at the first element. It proceeded by iteratively comparing the positions indicated by each pointer, handling three possible cases at each step. 1) If the pointer position of the derived sequence was smaller than that of the ancestral sequence, this indicated that the ancestral sequence matched the reference at the derived sequence’s pointer position, whereas the derived sequence contained a non-reference state. A mutation was therefore inferred, using the reference state as the ancestral state and the derived sequence’s state as the derived state (Supplementary Fig. 9a). The pointer for the derived sequence was then advanced by one position. 2) If both pointers referred to the same genomic position, this indicated that the states of both sequences are different with the reference state at that position. The corresponding states of both sequences were compared, and if they differed, a mutation was inferred (Supplementary Fig. 9b). Both pointers were then advanced by one position. 3) If the pointer position of the derived sequence was larger than that of the ancestral sequence, this indicated that the derived sequence matched the reference at the ancestral sequence’s pointer position, whereas the ancestral sequence contained a non-reference state (Supplementary Fig. 9c). A mutation was subsequently inferred, with the ancestral sequence’s state as the ancestral state and the reference state as the derived state. The pointer for the ancestral sequence was then advanced by one position. This process repeated until both pointers reached the end of their lists. Supplementary Algorithm 1 formalizes this procedure.

After traversal, site-specific mutations were identified. For indels spanning multiple adjacent positions, these were treated as a single mutational event in a subsequent post-processing step. Overall, this method enabled the simultaneous inference of both SNVs and indels, thereby providing the phylogenetic framework with comprehensive support for all mutation types.

### Mutation parsing for efficient inference of variation states

In a mutation-annotated tree, the cumulative set of mutations from the root to a node defines the genetic composition of the node. Although internal nodes lacked direct sequence data, their variation states were reconstructed by sequentially applying all mutations along the ancestral path. This reconstruction, named as mutation parsing, was essential for both sequence placement and lineage tracing (Supplementary Fig. 1b). The parsing procedure required an initial variation states list (typically empty if starting from the root) and processed mutations sequentially, as their effects accumulated along branches. Because different mutation types had distinct structural properties, SNVs, insertions, and deletions were parsed according to the following procedures (Supplementary Fig. 2).

For a single-nucleotide variant, the algorithm first retrieved the current state at the target position, returning the reference genome state if the position was absent from the variation state list. If the current state matched the mutation’s ancestral allele, it was updated to the derived allele; otherwise, the process terminated with an error.

Insertions were classified into two cases according to whether an insertion had coordinates or not in the reference genome. First, reference-anchored insertions indicated that all inserted nucleotides had corresponding reference positions. For example, -100TTT represented a reversion of a prior deletion, and the genomic positions of the inserted fragment was 100, 101, and 102, respectively. Second, expanding insertions indicated that all or part of the inserted sequence lacked corresponding reference coordinates. In such cases, a backtick symbol (`) was used to separate the reference-anchored portion from the novel sequence. For example, -200T`AA was an expanding insertion, where AA was the novel insertion. The number of reference positions affected by the insertion equals the length of the derived allele minus the length of the novel sequence following the backtick symbol. Each affected positions were then updated with the corresponding derived allele. If a backtick symbol was present, the novel sequence was appended to the last affected position. Before the insertion was applied, the algorithm verified that the current state at the target position was a deletion (“-”) to ensure biological validity.

Deletion parsing addressed the complexity of recurrent indels. We started at the mutation position and compared the current state with the mutation ancestral allele prefix. The current state could consist of a single nucleotide or an inserted sequence string. If these strings matched, we proceeded to subsequent positions and progressively removed the matched segment from the ancestral allele. Parsing continued until the entire ancestral alleles associated with the deletion were processed.

After converting all mutations into variation states, the resulting list was finalized by removing any entries identical to the reference genome, yielding the genomic variants of the analyzing node. The pseudo-code for the mutation parsing process is presented in Supplementary Algorithm 2.

### Mutation annotation, time calibration, and resolving polytomies

Mutation annotation and time calibration is important for the downstream epidemiology analysis. Additionally, time-calibrated nodes are essential for the integration of temporal metadata to solve the phylogenetic uncertainty (Fig. 2b). Branch-specific mutations were assigned according to the principle of parsimony^23,38,39^. The temporal information of internal nodes was inferred using an optimized implementation of TreeTime maximum likelihood^20^. Both SNVs and indels were considered when counting mutations and calculating likelihoods along branches. The likelihood was based on the commonly used Poisson probability^23,40,41^ 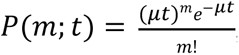, where *t* represented the branch length (in days), *m* denoted the number of mutations on the branch, *μ* was the mutation rate estimated from the data^23^ (0.105 per genome per day), and *μt* was the expected number of mutations.

To accelerate the likelihood calculation process, we pre-computed and stored a lookup table containing the likelihood values of observing a specific number of mutations across a wide range of possible branch lengths (in days). This eliminated redundant calculation during the global tree inference. The tree was then partitioned into relatively uniform clades, and independent post-order and pre-order traversals were performed on these subtrees using multiple threads. Remaining undivided sections were processed after their dependent clades completed the computation (Supplementary Fig. 10).

The UFA-EpiTree allowed the introduction of internal branches that do not carry any mutations. We employed a maximum likelihood approach to select the optimal topology when resolving such mutation-free branches. When a new non-mutated internal node was introduced, its branch length influenced the branch length of its children. Thus, identifying the most likely topology was equivalent to estimating the most probable time for the newly introduced node given the observed mutational data. The permissible time range for the new node was bounded by the time of its prospective parent and children (Fig. 2c). For child nodes that carried mutations, the expected time required for those mutations to occur provided an additional temporal constraint, which reduced the searching space and accelerated the searching speed. This constraint was implemented using the adjusted time, the same concept applied in strain placement. The adjusted searchable time ranges did not affect the calculation of likelihoods.

Let *P* denote the parent node and *Cᵢ* the original children of *P* prior to the introduction of the new node. Upon adding the new node, each child *Cᵢ* was reassigned branch length. *C_i_* was placed as a sibling of the new node if its adjusted time preceded or equaled that of the new node; otherwise, it became a direct child of the new node. The earliest possible time for the new node equaled that of *P*, corresponding to a branch length of zero and obviating the need for the introduction of the new node. The latest permissible time was when the new node retained at least two children, ensuring a bifurcation topology. Within this interval, the likelihood of each candidate topology was computed as:

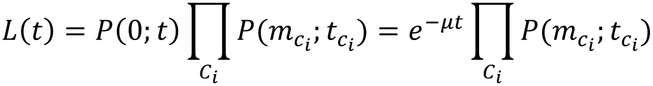

where *t* represents the branch length of the new node, *e*^−*μt*^ = *P*(0; *t*) is the Poisson probability of observing no mutation on the new branch, *μ* is the mutation rate, *μt* is the expected number of mutations on the new branch. The child *Cᵢ* is the original child of the parent, *m_ci_* and *t_ci_* denote the observed number of mutations and the branch length (in days) of the branch leading to child *C_i_* , respectively, and *P*(*m_ci_*; *t_ci_*) is given by the Poisson likelihood defined above. For computational convenience, we worked with the log-likelihood *log*(*L*).The pre-computed likelihood lookup table was used to accelerate this process. We evaluated the log-likelihood across all possible values of *t* within the limited range and selected the branch length that maximized the likelihood. Then its corresponding topology was chosen as the final configuration. Naturally, if *t̂* equaled zero, no non-mutated internal node was generated.

### Sequential determination of target node for sequence placement

To identify the optimal placement position for a new strain, we implemented a sequential determination process. At each step, if multiple candidates were obtained, the algorithm proceeded to the next step until a single candidate node was identified. 1) Following the maximum parsimony principle, the primary criterion was the number of mutational differences (mismatches) between the new strain and each node in the existing mutation-annotated time tree. Candidate nodes with the minimum mismatches were retained. 2) Among the candidate nodes with the identical number of mismatches, preference was given to the nodes with the fewest back mutations (reversions to an ancestral state). 3) If multiple candidate nodes remained, we examined the shortest evolutionary path and selected the nodes with the minimum total number of mutations from the root. 4) We examined the number of indels between the candidate nodes and the new strain. The one with the fewest indels preferred because indels are less frequent than nucleotide substitutions. 5) Among multiple candidates, the node with the closest adjusted date to the collection date of new strain was selected, measured as min( *l*_dis_ ). To make *l*_dis_ comparable among candidates, the number of mutations had to be considered since mutations require time to accumulate along a branch. As expected, the adjustment method depended on the placement scenario, and three cases are shown in Supplementary Fig. 11. In the first case, the new strain is connected to the candidate node, and the branch length is *l* (in days). The expected duration for the observed number of mutations to occur is 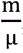, where μ is the mutation rate and *m* the number of mutations occurred on the new branch. Then 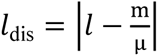 in this case. In the other two cases, there is an internal branch between the candidate node and its parent node. Then 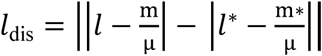 where *l*^∗^ (in days) is the length of candidate node and *m*^∗^ is the number of mutations occurred between the candidate node and its parent. The candidate that minimized this distance was selected. 6) Remaining candidates were resolved by matching the country of origin. 7) A final geographic criterion prioritized candidates from the same province or administrative region as the new strain. If multiple candidates remained after applying all criteria, one target node was randomly selected as the final placement target.

### Placement of new strain into the mutation-annotated time tree

After the target node was identified, the new strain was placed into the mutation-annotated time tree as either a sibling or as a child of the target node (Supplementary Fig. 12). The placement was determined by both the type of the target node (a leaf or an internal node) and the temporal relationship between the new strain and the target node. If the target node was a leaf, the new strain was attached as its sibling, and the new strain appeared as a new child of the target node’s parent. If the target node was an internal node, the new strain was attached either as a sibling or a child of the target node (Supplementary Fig. 12). Temporal consistency was enforced in all placement scenarios. For all the cases, the collection date of the new strain had to be more recent than the inferred date of the target’s parent. If a new strain violated this temporal constraint, it was deferred to subsequent processing batches.

Here, we used the node of interest to indicate the parent of the new leaf after the placement. When the new strain was attached as a child of the target node, the target node itself was the node of interest. When the new strain was attached as a sibling of the target node, the target’s parent was the node of interest. In the latter case, the target node served as an assistant, facilitating the identification of shared mutations between the new strain and the target node. If shared mutations existed, a new intermediate node was created to represent their shared evolutionary history. Otherwise, the new strain was attached directly as a child of the node of interest. Finally, a topology re-inference step determined whether a non-mutated internal branch should be introduced. This overall procedure was provided (Supplementary Fig. 12). The pseudo-code is presented in Supplementary Algorithm 3.

### Landmark-guided parallel heuristic search

Because recurrent mutations and convergent evolution widely exist in the evolution of SARS-CoV-2, it complicated the placement process. To identify the target node, we pre-selected a set of landmark nodes distributed throughout the entire tree to parallelize the heuristic search. All landmark nodes were internal nodes, the branches of which contained mutations and had more than 5,000 descendants. We then compared the new strain with each landmark node. We obtained landmark nodes with the minimal mismatch. To mitigate the risk of local optima and account for recurrent mutations, we allowed a tolerance of five mutations to include more landmark nodes. The set of landmark nodes indicated the probable clades for the further procedure of placement. For each selected landmark node, we expanded the search range to its lateral branches by tracing its ancestral lineage upward and then traversed downward along each lateral branch for a predefined backtracking radius. The backtracking radius was 30 mutations. All lateral branches yielding a mismatch less than a threshold were included into the search space. Therefore, the final search space was composed of the descendants of the chosen landmark nodes and the identified lateral branches. As the search procedure within each clade could be processed independently, it was parallelized.

### Lineage-based subtree pruning

To further reduce the searching cost within each candidate clade, we developed a lineage-based subtree pruning strategy that avoids exhaustive evaluation of all descendant nodes. During traversal, we recorded the minimum number of mismatches observed along the lineage under examination, and set a threshold as this minimum plus five. Since the observed minimum was subject to change during traversal, the threshold was updated accordingly. The search continued as long as the number of mismatches remained below the threshold. Once the number of mismatches reached or exceeded the threshold, the traversal along the examining lineage was terminated, and the corresponding downstream subtree was excluded from further evaluation (Supplementary Fig. 13).

This configuration generally balanced efficiency and accuracy. To further ensure the global optimal could be reached, we introduced two quality-control steps. First, if the best placement had a minimum mismatch greater than 3, the threshold was relaxed to the minimum number plus 7 and the search was repeated, as the initial threshold might have been too stringent and might cause the search to miss the optimal region. Second, if the best placement had a minimum mismatch of 10 or greater, the lineage-based pruning strategy was disabled altogether and an exhaustive search was performed.

### Performance benchmarking of sequence placement

To evaluate the computational efficiency of the placement algorithm across diverse phylogenetic contexts, 1,000 sequences were randomly selected to serve as representatives. Each selected strain was temporarily removed from the UFA-EpiTree, and the time required for its re-integration was measured. This benchmarking procedure was repeated 10 times to ensure the reliability of the timing measurements.

### Evidence-driven inference of ambiguous nucleotides

Ambiguous nucleotide states were handled in two stages: immediate inference during strain placement and postponed inference during tree refinement. Both inferences follow the parsimony principle. The difference lies in whether more evidence is needed to infer ambiguous nucleotides.

During placement, an ambiguous state in the query sequence was resolved as follows. If the target node and its parent carried the same state at the corresponding site, this shared state was compared with the candidate states represented by the ambiguous nucleotide. When the shared state was among these candidates, the ambiguous state was replaced by it; otherwise, the original ambiguous state was retained. If the target node and its parent differed at that site, the ambiguous state was kept unchanged and left for postponed inference.

During tree refinement, an ambiguous leaf state was inferred from its sibling nodes at the corresponding site. A node was considered eligible if its state matched the ambiguous state and had the same length. Inference was performed only when all unambiguous siblings were eligible and shared the same state; this shared state was then assigned to the leaf. If any sibling carried a non-matching state, no inference was made and the original ambiguous state was retained. For internal nodes, all descendant leaves were examined at each ambiguous site. A descendant node was considered eligible in the same sense as above. An update required at least five eligible leaves and at least 40% descendant leaves eligible. All these eligible leaves had to be distributed across at least two immediate child clades of the internal node, so that the inference was not driven by a single descendant lineage. When these criteria were met, the state supported by the largest number of eligible leaves was assigned to the internal node. If any criterion was unmet, or if two or more states received equal support, the original ambiguous state was retained. Once a state was assigned, it was propagated along descendant paths and stopped when a different state was encountered. After these state updates, mutations along the affected branches were re-inferred to reflect the resolved states.

### Data quality control of UFA-EpiTree

To ensure the accuracy and consistency of UFA-EpiTree, we implemented a data review protocol comprising four procedures. First, because UFA-EpiTree integrated samples from multiple databases, redundant entries might appear when the same sample was associated with different accession numbers. Duplicates were identified using the related ID metadata provided by NGDC^24^, and only one representative was retained—prioritizing GenBank entries when available. Additionally, version-controlled databases such as GenBank^42,43^ usually append suffixes of accession numbers (e.g., “.1”, “.2”) to updated records. When multiple versions of the same sample co-existed in UFA-EpiTree, only the latest version was retained.

Second, in some cases, samples might have been withdrawn by submitters. To maintain synchronization with source databases, these samples were identified and removed from UFA-EpiTree. For GISAID entries, their presence in the current metadata table determined their retention. For GenBank samples, withdrawal was inferred from specific annotation fields, such as “The record was removed at the submitter’s request” or “The sequence has been updated”. Samples matching these criteria were removed.

Sequence revisions by submitters were tracked and reconciled. In version-controlled databases such as GenBank, updates were explicitly indicated through accession number suffixes (e.g., “.1”, “.2”). For other databases, updates could be detected indirectly, as metadata changes or anomalies often signaled potential revisions. When such anomalies indicated that over 50% of samples within a clade have been modified, the entire clade was temporarily pruned from the tree. The latest versions of all pruned samples were then obtained and re-placed to ensure phylogenetic consistency and data currency.

Finally, data might be uploaded to multiple databases, raising concerns about data consistency. We did observe inconsistencies among samples with identical names and metadata across different databases. These inconsistencies were mainly found in sequence length and sequence ends. Such discrepancies were likely due to poor sequencing quality at the sequence ends. To address this issue, samples exhibiting high mutation frequency at the ends were screened out. Subsequently, the sample with the shorter length between two databases was selected and kept.

### Common samples for UFA-EpiTree and UShER

To enable a direct comparison between the UFA-EpiTree and UShER, we extracted matching subtrees comprising their common samples. Common samples were identified by comparing accession numbers. In total, 1,529,942 common samples were identified between the UShER tree (public-2025-07-09.all.masked.pb.gz) and the UFA-EpiTree (data.2025-07-09.tar.xz), serving as the basis for subsequent comparative analysis.

### Comparison of UFA-EpiTree and UShER tree

To compare UFA-EpiTree and UShER tree, the UFA-EpiTree had to be transformed into a SNV-only structure because UShER considered only SNVs. Therefore, all insertions and deletions were removed from the UFA-EpiTree. Additionally, internal nodes of UFA-EpiTree may retain ambiguous states because UFA-EpiTree implemented the postponed inference process for ambiguous nucleotides. Ambiguous internal node states that encompassed the ancestral allele were resolved to that specific allele—for instance, a “Y” state (representing C or T) with an ancestral state “T” was reassigned as “T”.

The UShER framework masked suspected erroneous variation sites^44^, which reduced the number of mutations on the UShER tree. These masked sites were determined by comparing the allele states in the UShER tree with the original sequence for each sample. The masking appeared to be incomplete because we observed that within the same UFA-EpiTree clade, some corresponding sequences in UShER were masked while others with the same nucleotide were not. Therefore, to ensure a fair comparison, a mutation was removed from the UFA-EpiTree only if more than 0.01% of samples within the affected clade had the corresponding site masked in the UShER dataset. If the frequency of masked site was low, the mutation was kept in UFA-EpiTree when comparing the two trees, although this increased the total number of mutations in UFA-EpiTree.

Finally, both extracted subtrees had to undergo topology optimization using their respective software tools because samples and mutations had been removed. The UFA-EpiTree was refined with its built-in polishing function, while the UShER tree was processed using matOptimize^45^. This process yielded two directly comparable subtrees, enabling quantification of mutational differences between UFA-EpiTree and UShER tree.

### Benchmarking using simulated SARS-CoV-2 genomic datasets

To evaluate the accuracy of different tree construction methods and assess the impact of indels, we simulated three SARS-CoV-2 genomic datasets with different indel frequencies: indel-free, normal indel frequency, and high indel frequency.

We first estimated the substitution model parameters for SARS-CoV-2. Two distinct sequence sets were randomly sampled from UFA-EpiTree. One set retained indels, while the other had indels completely removed. Each sequence set contained 1,000 sequences. These two datasets were used to infer two parameter sets, one for indel-free sequences and the other for indel-containing sequences. The general time reversible with gamma distribution (GTR+G) model was selected, and the model parameters were inferred using the ModelFinder^46^ module in IQ-TREE. The parameters were inferred from the two distinct sequence sets, respectively (Supplementary Table 5).

The two parameter sets were inferred for two simulation settings: indel-free and normal indel frequency. To obtain the simulation setting for high indel frequency, we manually set the insertion and deletion frequencies to 10-fold higher than the originally inferred values (Supplementary Table 5). Then we performed 500 replicates for each simulation setting. For each replicate, we first generated one ground-truth phylogenetic tree containing 100 genomic sequences with IQ-TREE, scaling branch lengths (via the -rlen option) to empirical divergence values estimated from UFA-EpiTree. The minimum branch length was set to the divergence corresponding to one mutation (1/29,903 bp; Supplementary Table 6). Given the ground-truth tree and the corresponding parameter set, we simulated one sequence dataset using the AliSim^47^ tool in IQ-TREE. Simulations used the reference genome (NC_045512) as the ancestral sequence without recombination. Then, for each simulated dataset, phylogenetic trees were reconstructed using UShER^2^, MAPLE^10^, UFA-EpiTree, IQ-TREE^31^ (maximum likelihood), and Neighbor Joining^30^, under default settings. Method performance was quantified by computing the Robinson-Foulds distance between the inferred tree and the ground-truth tree. The Robinson-Foulds distance was computed via the dist.topo() function in the ape package^30^ with the PH85 method^48^.

## Data and Code Availability

The UFA-EpiTree dataset (version data.2025-07-09), a mutation-annotated time tree covering 6,369,746 SARS-CoV-2 genomic sequences, was utilized to evaluate algorithm performance and to conduct relevant phylogenetic analyses. It is available at https://ngdc.cncb.ac.cn/ncov/apis/archives/ and archived at https://zenodo.org/records/25708593 (DOI: 10.5281/zenodo.25708593). The UShER tree (public-2025-07-09.all.masked.pb.gz) was downloaded from https://hgdownload.gi.ucsc.edu/goldenPath/wuhCor1/UShER_SARS-CoV-2/. The UFA-EpiTree framework, including the core algorithm implementation, data-processing scripts is available at https://github.com/EvolGenLab/CGB/tree/main/UFA-EpiTree.

## Acknowledgments

This work was supported by the National Natural Science Foundation of China to J.Y. (no. 32600774), , to D.Y. (no. 32400511), to H.L. (no. 32630018), and to Z.H. (no. 32300504), the National Key R&D Program of China (no. 2022YFF1203202), the Eastern Talent Plan Leading Project (to H.L.), Shandong Province Higher Education Institution Youth Innovation and Technology Support Program (to Z.H., no. 2023KJ179), and Taishan Scholar Young Expert Program of Shandong Province (to Z.H., no. tsqn202408254).

## Contributions

J.Y., J. Zhang, J.Zhu, D.Y., Z.H., W.Z. and H.L. conceived and designed the study. J.Y., J. Zhang, J.Zhu, and D.Y. designed the algorithm and data structures. J.Y., J. Zhang, D.Y. and H.L. developed the software. J. Zhang, J. Zhu, Z.L., B.T. and Y.L. operated and maintained the software and computational pipeline. J. Zhang, J. Zhu and B.T. collected and curated the datasets. J.Y., J. Zhang and D.Y. developed the analysis scripts and performed the analyses. Y.Y. provided mathematical guidance. J.Y., J. Zhang and D.Y. drafted the manuscript. Z.H., Z.W., G.Z., W.Z. and H.L. reviewed and edited the manuscript. J.Y., Z.H., W.Z. and H.L. supervised the study and acquired funding. All authors read and approved the final manuscript.

## References

1. Sayers, E.W. et al. Database resources of the National Center for Biotechnology Information. Nucleic Acids Res 49, D10–D17 (2021).

2. Turakhia, Y. et al. Ultrafast sample placement on existing trees (UShER) enables real-time phylogenetics for the SARS-CoV-2 pandemic. Nat. Genet. 53, 809–816 (2021).

3. Varilly, P. et al. Scalable near-real-time Bayesian phylogenetics for outbreaks with Delphy. Nature 658, 747–756 (2026).

4. Hadfield, J. et al. Nextstrain: real-time tracking of pathogen evolution. Bioinformatics 34, 4121–4123 (2018).

5. Cheng, Y.X. et al. covSampler: A subsampling method with balanced genetic diversity for large-scale SARS-CoV-2 genome data sets. Virus Evol. 8, veac071 (2022).

6. Jian, F.C. et al. Evolving antibody response to SARS-CoV-2 antigenic shift from XBB to JN.1. Nature 637, 921–929 (2025).

7. Subissi, L. et al. An updated framework for SARS-CoV-2 variants reflects the unpredictability of viral evolution. Nat. Med. 30, 2400–2403 (2024).

8. Berger, S.A., Krompass, D. & Stamatakis, A. Performance, accuracy, and web server for evolutionary placement of short sequence reads under maximum likelihood. Syst Biol 60, 291–302 (2011).

9. Matsen, F.A., Kodner, R.B. & Armbrust, E.V. pplacer: linear time maximum-likelihood and bayesian phylogenetic placement of sequences onto a fixed reference tree. BMC Bioinf. 11, 538 (2010).

10. De Maio, N. et al. Maximum likelihood pandemic-scale phylogenetics. Nat. Genet. 55, 746–752 (2023).

11. Liu, X. et al. A comprehensive evolutionary and epidemiological characterization of insertion and deletion mutations in SARS-CoV-2 genomes. Virus Evol. 7, veab104 (2021).

12. Yang, J.N. et al. A noncoding A-to-U kozak site change related to the high transmissibility of Alpha, Delta, and Omicron VOCs. Mol Biol Evol 40, msad142 (2023).

13. Meng, B. et al. Recurrent emergence of SARS-CoV-2 spike deletion H69/V70 and its role in the Alpha variant B.1.1.7. Cell Rep 35, 109292 (2021).

14. Dawood, R.M. et al. Bioinformatics prediction of B and T cell epitopes within the spike and nucleocapsid proteins of SARS-CoV2. J Infect Public Health 14, 169–178 (2021).

15. Suryadevara, N. et al. Neutralizing and protective human monoclonal antibodies recognizing the N-terminal domain of the SARS-CoV-2 spike protein. Cell 184, 2316–2331 (2021).

16. De Maio, N., Ly-Trong, N., Martin, S., Minh, B.Q. & Goldman, N. Assessing phylogenetic confidence at pandemic scales. Nature 647, 472–478 (2025).

17. Yu, D. et al. CGB 2.0: an interactive framework for ultra-large mutation-annotated time trees. medRxiv (2027).

18. Yu, D. et al. Global cold-chain related SARS-CoV-2 transmission identified by pandemic-scale phylogenomics. Zool Res 43, 871–874 (2022).

19. Tran-Kiem, C. et al. Fine-scale patterns of SARS-CoV-2 spread from identical pathogen sequences. Nature 640, 176–185 (2025).

20. Sagulenko, P., Puller, V. & Neher, R.A. TreeTime: Maximum-likelihood phylodynamic analysis. Virus Evol 4, vex042 (2018).

21. Saitou, N. & Nei, M. The neighbor-joining method: a new method for reconstructing phylogenetic trees. Mol Biol Evol 4, 406–425 (1987).

22. Wu, F. et al. A new coronavirus associated with human respiratory disease in China. Nature 579, 265–269 (2020).

23. Yu, D. et al. Coronavirus GenBrowser for monitoring the transmission and evolution of SARS-CoV-2. Brief Bioinform 23, bbab583 (2022).

24. Bedford, T. et al. Cryptic transmission of SARS-CoV-2 in Washington state. Science 370, 571–575 (2020).

25. Akaishi, T. Comparison of insertion, deletion, and point mutations in the genomes of human adenovirus HAdvC-2 and SARS-CoV-2. Tohoku J Exp Med 258, 23–27 (2022).

26. Zhao, W.-M. et al. The 2019 novel coronavirus resource. Hereditas (Beijing) 42, 212–221 (2020).

27. Gong, Z. et al. An online coronavirus analysis platform from the National Genomics Data Center. Zool Res 41, 705–708 (2020).

28. Li, C.P. et al. RCoV19: A One-stop hub for SARS-CoV-2 genome data integration, variant monitoring, and risk pre-warning. Genom Proteom Bioinf 21, 1066–1079 (2023).

29. Song, S.H. et al. The global landscape of SARS-CoV-2 genomes, variants, and haplotypes in 2019nCoVR. Genom Proteom Bioinf 18, 749–759 (2020).

30. Paradis, E. & Schliep, K. ape 5.0: an environment for modern phylogenetics and evolutionary analyses in R. Bioinformatics 35, 526–528 (2019).

31. Minh, B.Q. et al. IQ-TREE 2: New models and efficient methods for phylogenetic inference in the genomic era. Mol Biol Evol 37, 2461–2461 (2020).

32. Robinson, D.F. & Foulds, L.R. Comparison of phylogenetic trees. Math Biosci 53, 131–147 (1981).

33. Mears, H.V. et al. Emergence of SARS-CoV-2 subgenomic RNAs that enhance viral fitness and immune evasion. PLoS Biol 23, e3002982 (2025).

34. Akaishi, T., Fujiwara, K. & Ishii, T. Insertion/deletion hotspots in the Nsp2, Nsp3, S1, and ORF8 genes of SARS-related coronaviruses. BMC Ecol Evol 22, 123 (2022).

35. Loewenthal, G. et al. A probabilistic model for indel evolution: differentiating insertions from deletions. Mol Biol Evol 38, 5769–5781 (2021).

36. Basak, S., Kayet, P., Ghosh, M., Chatterjee, J. & Dutta, S. Emergence of genomic diversity in the spike protein of the “Omicron” variant. Viruses 15, 2132 (2023).

37. Bryant, D. On the uniqueness of the selection criterion in Neighbor-Joining. J Classif 22, 3–15 (2005).

38. Sankoff, D. Minimal mutation trees of sequences. SIAM J Appl Math 28, 35–42 (1975).

39. Hartigan, J.A. Minimum mutation fits to a given tree. Biometrics 29, 53–65 (1973).

40. Hu, W.J. et al. Genomic inference of a severe human bottleneck during the Early to Middle Pleistocene transition. Science 381, 979–984 (2023).

41. Li, H. & Stephan, W. Inferring the demographic history and rate of adaptive substitution in *Drosophila*. PLoS Genet 2, e166 (2006).

42. Chen, F.Z. et al. CNGBdb: China National GeneBank DataBase. Yi Chuan 42, 799–809 (2020).

43. Benson, D.A. et al. GenBank. Nucleic Acids Res 41, D36–D42 (2013).

44. Turakhia, Y. et al. Stability of SARS-CoV-2 phylogenies. PLoS Genet 16, e1009175 (2020).

45. Ye, C. et al. matOptimize: a parallel tree optimization method enables online phylogenetics for SARS-CoV-2. Bioinformatics 38, 3734–3740 (2022).

46. Kalyaanamoorthy, S., Minh, B.Q., Wong, T.K.F., von Haeseler, A. & Jermiin, L.S. ModelFinder: fast model selection for accurate phylogenetic estimates. Nat. Methods 14, 587–589 (2017).

47. Ly-Trong, N., Naser-Khdour, S., Lanfear, R. & Minh, B.Q. AliSim: A fast and versatile phylogenetic sequence simulator for the genomic era. Mol Biol Evol 39, msac092 (2022).

48. Penny, D. & Hendy, M.D. The use of tree comparison metrics. Syst Zool 34, 75–82 (1985).

