## Supplementary material for "UFA-EpiTree: Ultra-fast, accurate construction and updating of total-variant genomic epidemiology trees"

*Corresponding authors: lihaipeng@sinh.ac.cn; zhaowm@big.ac.cn

Supplementary Algorithm 1: Dual-pointer mutation inference

```
Input:
  - S_from: List of variation states (From), sorted by position
  - S_to: List of variation states (To), sorted by position
Output:
  - M: List of mutations

Initialize p_f = 0, p_t = 0  // Pointers for S_from and S_to
M = []  // Mutation list

while p_f < len(S_from) OR p_t < len(S_to) do
    if p_t >= len(S_to) then  // Only S_from has elements left
        Add mutation(S_from[p_f].pos, S_from[p_f].state, REF) to M
        p_f += 1
    else if p_f >= len(S_from) then  // Only S_to has elements left
        Add mutation(S_to[p_t].pos, REF, S_to[p_t].state) to M
        p_t += 1
    else
        pos_f = S_from[p_f].position
        pos_t = S_to[p_t].position

        if pos_t < pos_f then
            Add mutation(pos_t, REF, S_to[p_t].state) to M
            p_t += 1
        else if pos_t == pos_f then
            if S_from[p_f].state != S_to[p_t].state then
                Add mutation(pos_t, S_from[p_f].state, S_to[p_t].state) to M
                p_f += 1
                p_t += 1
        else  // pos_t > pos_f
            Add mutation(pos_f, S_from[p_f].state, REF) to M
            p_f += 1

Return M
```

### Supplementary Algorithm 2: Mutation parsing strategy

Input:
- initial_state_list: Initial variation states (empty for root)
- mutation_sequence: Ordered list of mutations from root to target node
- reference_genome: Reference sequence

Output:
- final_state_list: Derived variation states after applying all mutations
- status: SUCCESS or ERROR

```
current_state_list = initial_state_list

for each mutation in mutation_sequence do
   switch mutation.type do
     case SNV:
       current_state = get_state_at_position(current_state_list, mutation.position)
       if current_state == NOT_FOUND then
         current_state = get_reference_base(reference_genome, mutation.position)
      end if
      if current_state != mutation.ancestral_allele then
        return ERROR(“Ancestral allele mismatch at position” + mutation.position)
      end if
      update_state(current_state_list, mutation.position, mutation.derived_allele)

    case INSERTION:
      current_state = get_state_at_position(current_state_list, mutation.position)
      if current_state != "-" then
        return ERROR(“Insertion requires deletion state at position” + mutation.position)
      end if

      if “`” in mutation.derived_allele then
        [ref_part, novel_part] = split(mutation.derived_allele, “`”)
        lastPositionInsertionLen = length(novel_part)
        derivedAlleleLen = length(mutation.derived_allele) - 1  // exclude “`”
      else
        lastPositionInsertionLen = 0
        derivedAlleleLen = length(mutation.derived_allele)
      end if
      occupiedPositionLen = derivedAlleleLen - lastPositionInsertionLen

      for i = 0 to occupiedPositionLen - 1 do
        target_pos = mutation.position + i
        if i < occupiedPositionLen - 1 then
          new_state = substring(mutation.derived_allele, i, 1)
        else
          if lastPositionInsertionLen > 0 then
            new_state = substring(mutation.derived_allele, i, 1) + novel_part
          else
            new_state = substring(mutation.derived_allele, i, 1)
          end if
        end if
```

```
              update_state(current_state_list, target_pos, new_state)
            end for

          case DELETION:
            remaining_allele = mutation.ancestral_allele
            current_pos = mutation.position

            while length(remaining_allele) > 0 do
              current_state = get_state_at_position(current_state_list, current_pos)
              if current_state == NOT_FOUND then
                current_state = get_reference_base(reference_genome, current_pos)
              end if

              match_len = longest_common_prefix(current_state, remaining_allele)
              if match_len == 0 then
                return ERROR(“Deletion parsing failed at position” + current_pos)
              end if

              // Remove matched portion
              remaining_allele = substring(remaining_allele, match_len)
              // Update current position to deletion state
              update_state(current_state_list, current_pos, “-”)
              current_pos = current_pos + 1
            end while
        end switch
       end for

       // Remove states identical to reference
       final_state_list = remove_reference_states(current_state_list, reference_genome)
       return final_state_list, SUCCESS
```

### Supplementary Algorithm 3: Integrate new strain into phylogenetic tree

Input:
- T: Target node
- NS: New strain with collection time t_ns
- tree: Current phylogenetic tree

Output:
- Updated tree with NS integrated

```
function INTEGRATE_QUERY(T, NS, tree)
  // Step 1: Determine placement relationship
  if IS_LEAF(T) then
    // Case 1: Target is leaf node
    if t_ns ≤ COLLECTION_TIME(T) then
      return DEFER_NS  // Temporal violation
    end if
    NI = PARENT(T)           // Node of Interest
    assistant = T
  else
    // Case 2: Target is internal node
    PT = PARENT(T)
    if t_ns ≤ COLLECTION_TIME(PT) then
      return DEFER_NS  // Temporal violation
    end if

    if t_ns > COLLECTION_TIME(T) then
      NI = T                 // New strain becomes child of Target
      assistant = null
    else
      // New strain is earlier than Target or intermediate attachment
      NI = PT                // New strain becomes sibling of Target
      assistant = T
    end if
  end if

  // Step 2: Execute ANSTNI procedure
  tree = ANSTNI(NI, NS, assistant, tree)

  // Step 3: Topology optimization
  tree = TOPOLOGY_REINFERENCE(tree)

  return tree
 end function

// ------------------------------------------------------------
// ANSTNI: Add New Strain to Node of Interest
// ------------------------------------------------------------
function ANSTNI(NI, NS, assistant, tree)
  // Step 1: Check for common mutations
  if assistant ≠ null then
    common_mutations = FIND_COMMON_MUTATIONS(NS, assistant)
```

```
  else
    common_mutations = ∅
  end if

  // Step 2: Handle based on common mutations
  if common_mutations ≠ ∅ then
    // Create intermediate node for shared evolutionary history
    intermediate = CREATE_NODE(parent=NI)
    ASSIGN_MUTATIONS(intermediate, common_mutations)

    // Reorganize topology
    if assistant ≠ null then
      REMOVE_CHILD(NI, assistant)
      ADD_CHILD(intermediate, assistant)
    end if
    ADD_CHILD(intermediate, NS)
    ADD_CHILD(NI, intermediate)
  else
    // Direct attachment
    ADD_CHILD(NI, NS)
  end if

  return tree
end function
```

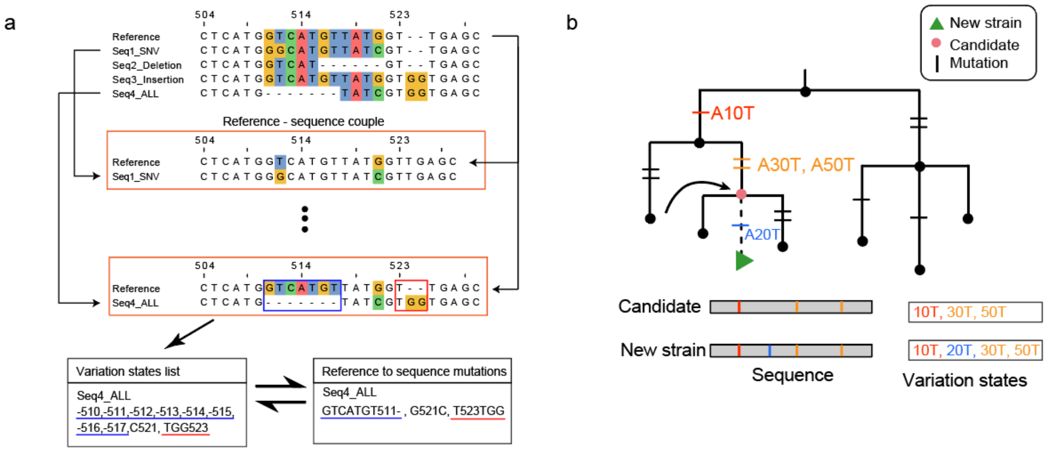


**Supplementary Figure 1. Schematic diagram of the highly efficient marking system.**

(a) An example illustrating the conversion among raw sequences, variation state lists, and mutation annotations. Polymorphic sites in the sequences are highlighted; deletions are marked with blue lines, and insertions with red lines.

(b) Each node in the tree corresponds to a sequence, including internal nodes that represent ancestral sequences. Each node is encoded as a compact variation state list. Mutations between any two nodes can be inferred by comparing their respective state lists. This panel illustrates the placement of a new strain, where the optimal attachment point is identified by computing the mismatch count between the variation state list of the new strain and that of each existing node.

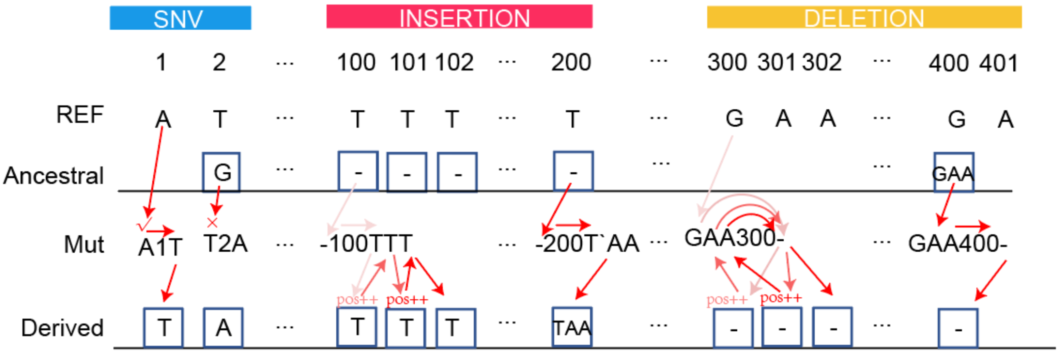


**Supplementary Figure 2. Mutation parsing.**

The figure presents examples of parsing different mutation types. Each example consists of six rows: the first row indicates the mutation type; the second row gives the reference-genome coordinate; the third row shows the reference state at that position; the fourth row displays the “Ancestral” state list; the fifth row specifies the mutation(s) to be applied; and the sixth row presents the resulting state list after parsing. Nucleotides enclosed in squares represent variation states that differ from the reference; positions without squares correspond to states identical to the reference and are therefore not stored in the list. Red arrows illustrate the parsing flow. For mutations affecting multiple positions, the order of operations is indicated by arrows that transition from light to dark shading.

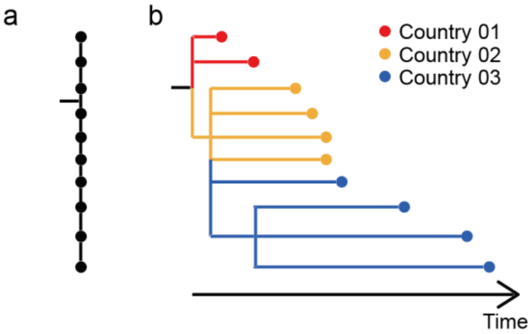


**Supplementary Figure 3. Schematic diagram of a polytomy, where a parent node has multiple non-mutated children.**

(a) A tree constructed without epidemiological information.

(b) The same tree constructed with epidemiological information, with samples colored by country and plotted along the time axis. A likelihood method is applied to resolve the polytomies.

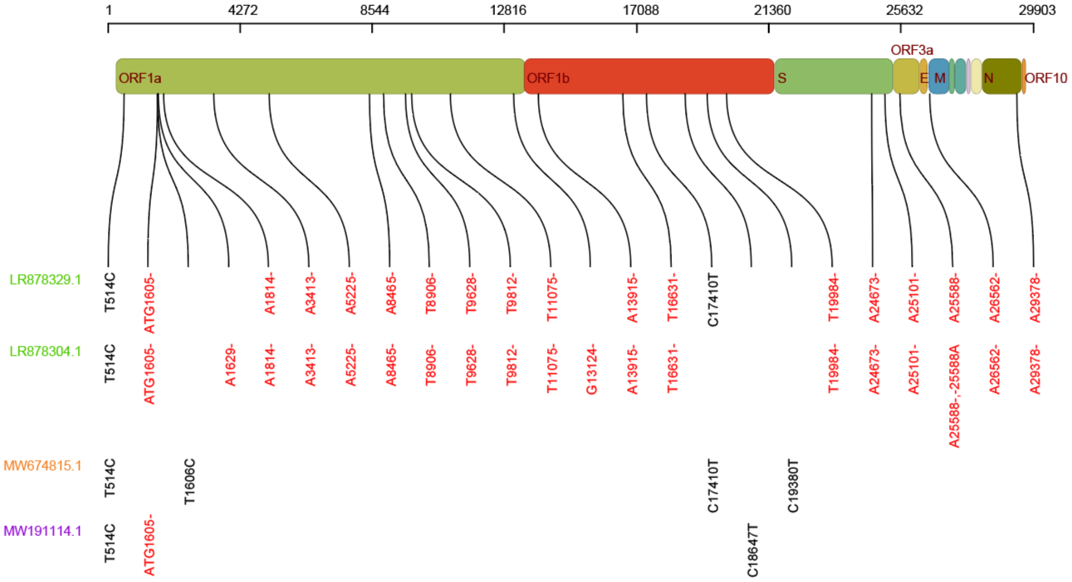


**Supplementary Figure 4. Mutation map of LR878329.1, LR878304.1, MW674815.1, and MW191114.1.**

The top panel shows the genome structure of SARS-CoV-2. Sample accession numbers are colored by country, and all indels are highlighted in red.

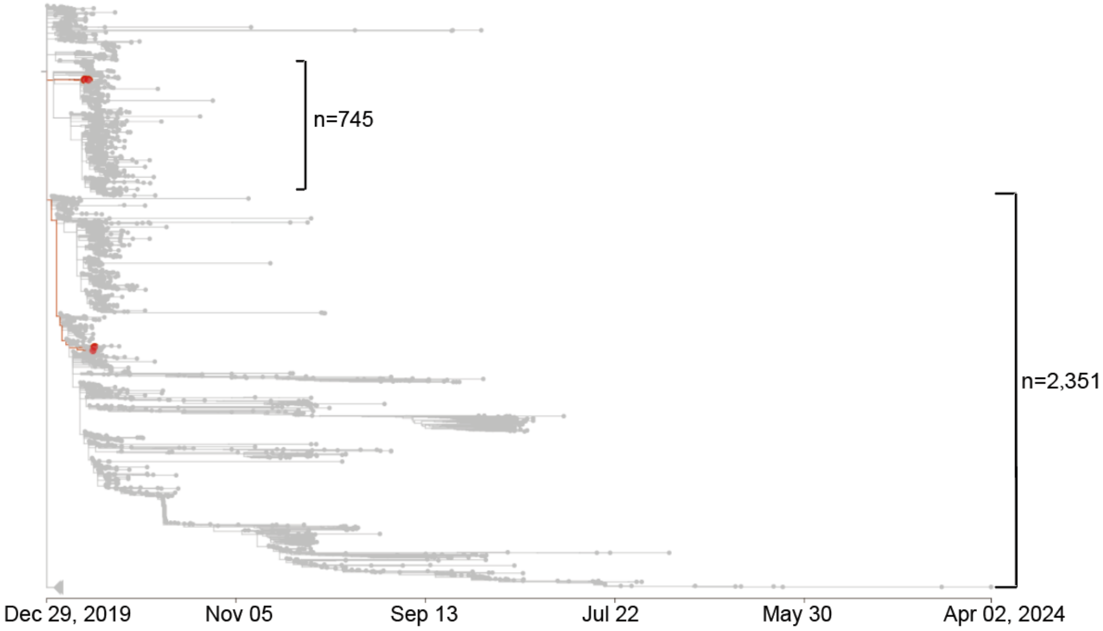


**Supplementary Figure 5. Phylogenetic lineage of MW191114.1, MW674815.1, LR878329.1 and LR878304.1 in UFA-EpiTree.** The four strains are highlighted in the lineage. The sizes of the two subclades ($n$) are shown.

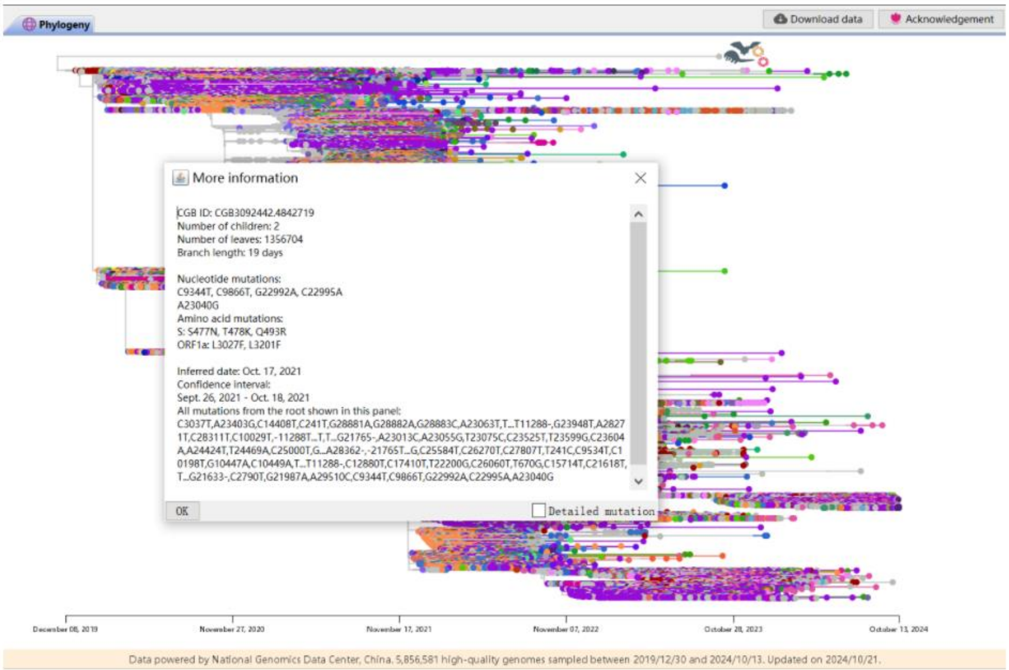


**Supplementary Figure 6. Node information provided by UFA-EpiTree.**

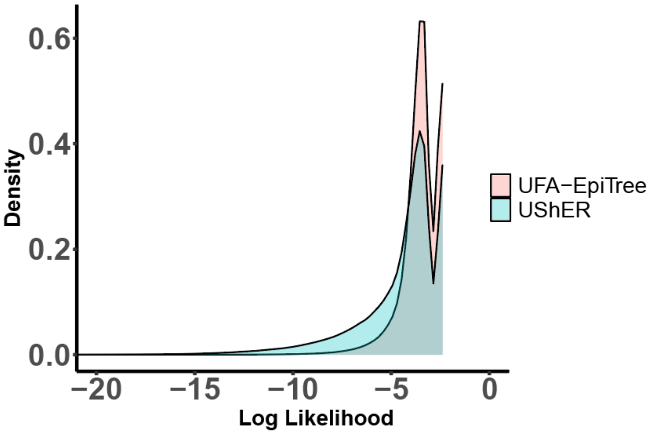


**Supplementary Figure 7. Density distribution of node-level log-likelihood values.** Regions with log-likelihood values below -20 are omitted for clarity, as extreme negative values produce long left tail in both distributions.

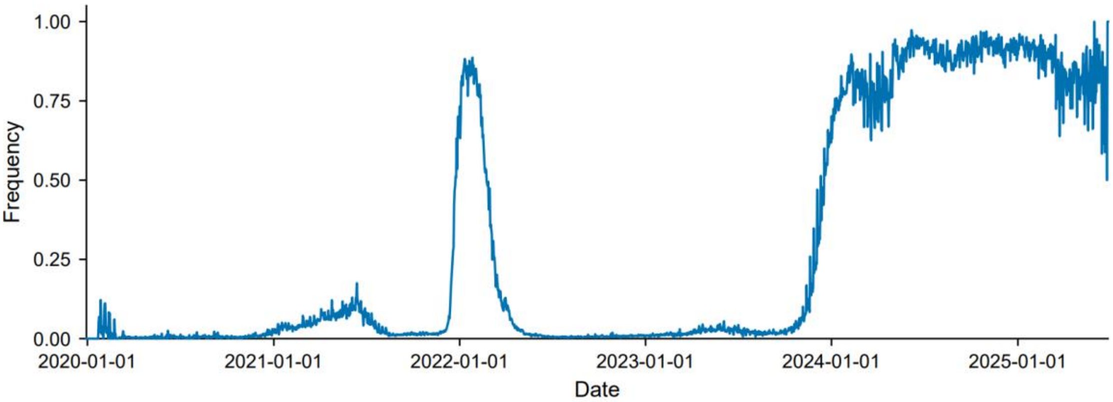


**Supplementary Figure 8. Daily frequency of expanding insertions.** The frequency was calculated as the number of samples carrying an expanding insertion divided by the total number of samples on each date.

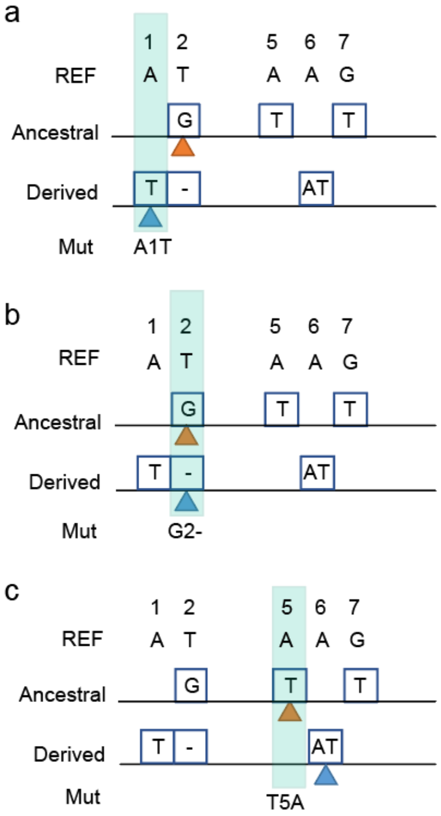


**Supplementary Figure 9. Schematic diagram of dual-pointer algorithm.**

(a) Pointer position of the derived sequence smaller than that of the ancestral sequence. The first row indicates the reference genome coordinate, the second row displays the corresponding state of the reference sequence, the third row displays the ancestral state list, and the fourth row displays the derived state list. The orange triangle indicates the pointer of the ancestral sequence/node, and the blue triangle indicates the pointer of the derived/new sequence. Nucleotides enclosed by squares represent variation states that differ from the reference; positions without squares indicate states identical to the reference, which are not stored in the lists. The bottom row illustrates the site-specific mutation inferred for the position currently indicated by the leading pointer.

(b) Both pointers refer to the same genomic position.

(c) Pointer position of the derived sequence larger than that of the ancestral sequence.

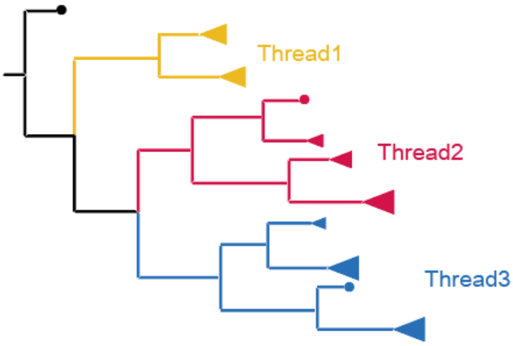


**Supplementary Figure 10. Computational acceleration strategy employed in UFA-EpiTree for time inference.** It shows the parallelized inference scheme, where clades processed by different threads are color-coded, and undivided sections are shown in black.

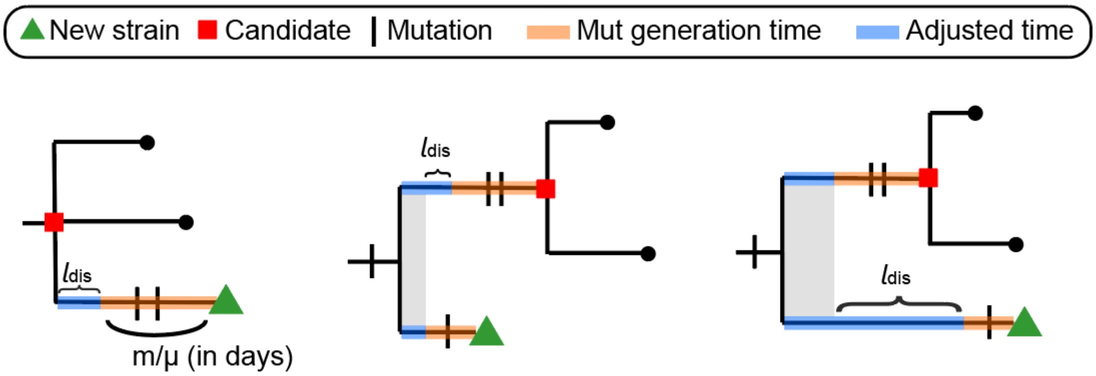


**Supplementary Figure 11. Schematic diagram of the adjusted time calculation for new strain placement.**

Three scenarios illustrate the adjusted time calculation when attaching a new strain to a candidate node. Branch lengths correspond to time (in days). The solid square denotes the candidate node to attach the new strain, and the solid triangle indicates the attached new strain. Mutations along branches are marked by notches. Here, $\mu$ denotes the mutation rate (per genome per day), and the mismatch count ($m$) equals the number of notches on the relevant branch. Orange shaded bands represent the expected time required for the observed mutations to accumulate ($m/\mu$), while blue bands indicate the resulting adjusted time distance ($l_{\mathrm{dis}}$) that is used to search the placement target.

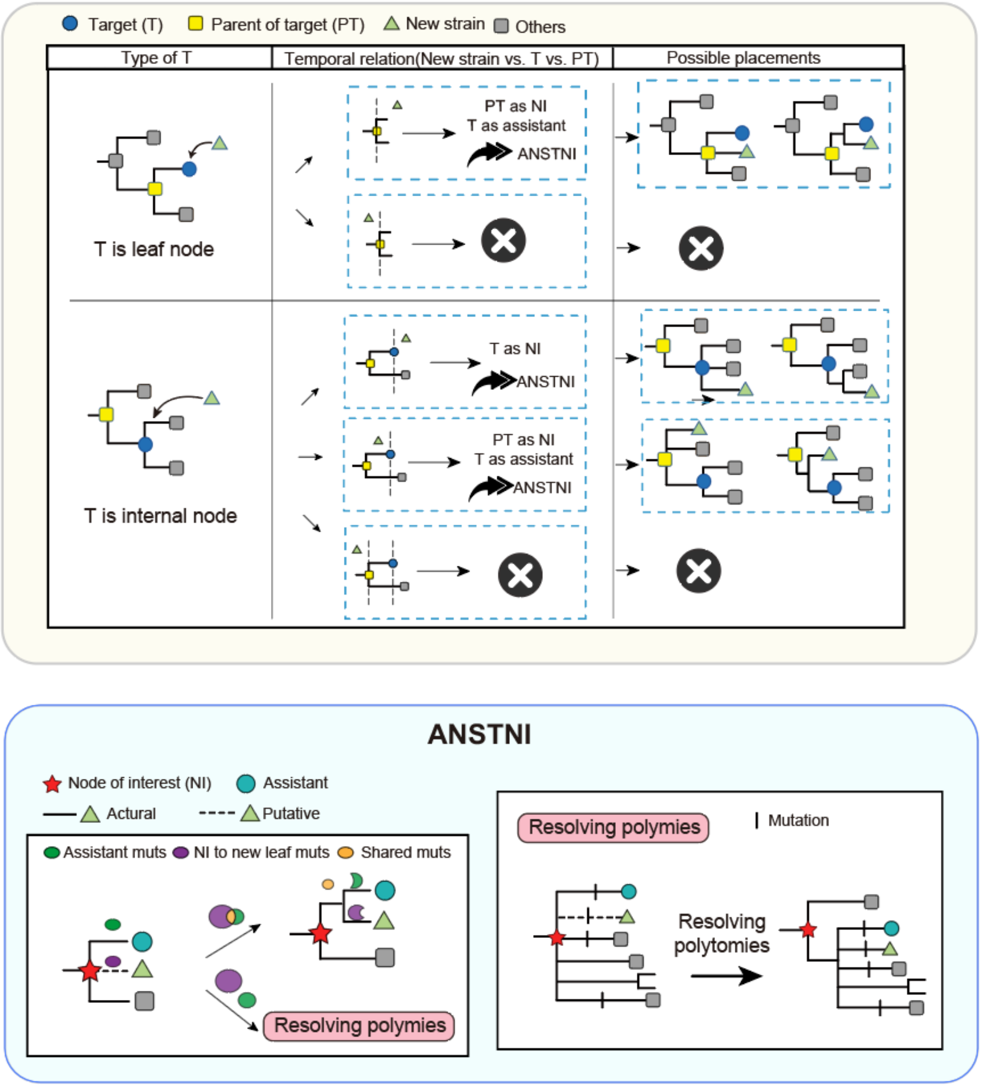


**Supplementary Figure 12. Schematic diagram of new strain placement and the ANSTNI procedure.**

The upper panel outlines the two primary placement scenarios, depending on whether the target (T) is a leaf node or an internal node. As shown in the middle column, the specific placement strategy is determined by the temporal relationships among the new strain, T, and the Parent of T (PT). The rightmost column illustrates the resulting topologies for each scenario. The lower panel illustrates the “add new strain to node of interest” (ANSTNI) procedure. If the new leaf shares mutations with the assistant node, a new intermediate node is created to harbor those shared mutations. If no shared mutations exist, the process proceeds to the step to resolve polytomies, which evaluates whether a non-mutated internal node should be introduced.

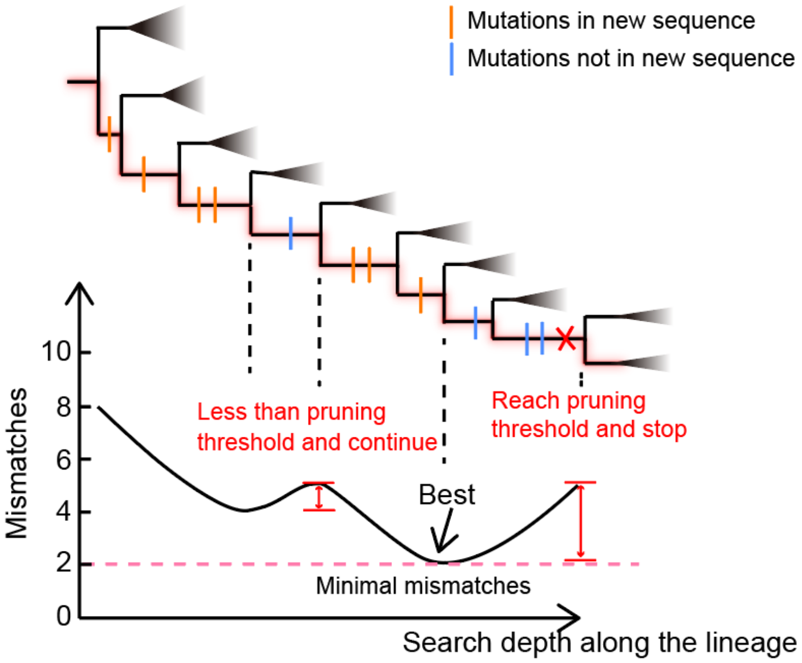


**Supplementary Figure 13. Schematic illustration of the lineage-based subtree pruning strategy.**

The upper part of the diagram displays an existing phylogenetic tree, in which unrelated clades are collapsed and represented by triangles. The lineage currently under traversal is highlighted in red. Mutations present in the new sequence are marked with orange notches, while those absent from the new sequence are indicated by blue notches. The lower part presents the mismatch curve along the traversed lineage. When the mismatch reaches the retracement threshold, the searching process is finished.

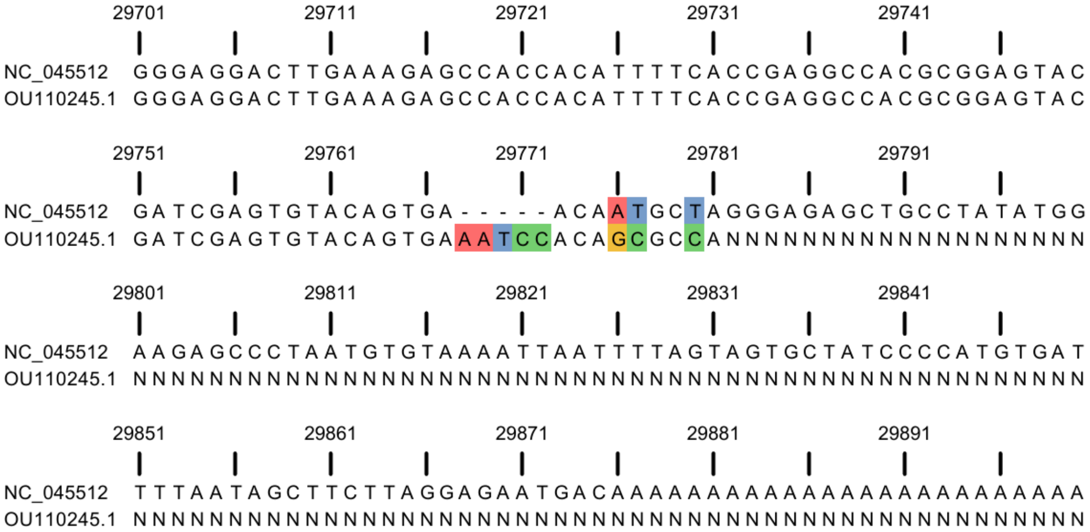


**Supplementary Figure 14. The related alignment between the reference genome and OU110245.1.**

**Supplementary Table 1. Expanding insertion distribution**

| Region | Count | Proportion | Causing frameshift | Non-frameshift | Percent of non-frameshift | Average insertion length (bp) |
| --- | --- | --- | --- | --- | --- | --- |
| ORF1a | 3805 | 14.92% | 2243 | 1562 | 41.05% | 11.68 |
| ORF1b | 1388 | 5.44% | 1060 | 328 | 23.63% | 6.12 |
| S | 7916 | 31.04% | 2128 | 5788 | 73.12% | 8.88 |
| ORF3a | 2343 | 9.19% | 532 | 1811 | 77.29% | 3.59 |
| E | 73 | 0.29% | 44 | 29 | 39.73% | 8.03 |
| M | 208 | 0.82% | 142 | 66 | 31.73% | 14.63 |
| ORF6 | 897 | 3.52% | 650 | 247 | 27.54% | 5.16 |
| ORF7a | 863 | 3.38% | 628 | 235 | 27.23% | 4.82 |
| ORF7b | 594 | 2.33% | 477 | 117 | 19.70% | 3.69 |
| ORF8 | 4433 | 17.38% | 3422 | 1011 | 22.81% | 2.63 |
| N | 567 | 2.22% | 298 | 269 | 47.44% | 9.08 |
| ORF10 | 496 | 1.94% | 479 | 17 | 3.43% | 2.97 |
| Coding region | 23583 | 92.46% | 12103 | 11480 | 48.68% | 6.97 |
| non-coding | 1923 | 7.54% | \ | \ | \ | 3.44 |
| Total | 25506 | 100.00% | \ | \ | \ | 6.71 |

**Supplementary Table 2. Comparison between UShER and UFA-EpiTree**

| Functions | UShER tools | UFA-EpiTree |
| --- | --- | --- |
| De-novo phylogenetic tree building from multiple MSAs | × | √ |
| Placement method | √ | √ |
| Integration of SNVs and indels | × | √ |
| Incorporation of spatiotemporal metadata in tree construction | × | √ |
| Availability of sample metadata on the tree | × | √ |
| Visualization | Relies on external tools | Provides build-in visualization framework |
| Tree format | Mutation-annotated tree | Mutation-annotated time tree |
| Topology optimization for sequence-identical samples | × | √ |
| Masking of certain genetic variations | √ | × |
| Sample source | All sources included | Only from human hosts |
| Automatic update | √ | √ |

**Supplementary Table 3. Variation states for different mutation types**

| Type | Format | Example | Annotation |
| --- | --- | --- | --- |
| SNV | Derived allele (A/T/C/G) + Position | T5, G23403 | |
| Insertion | Derived allele (inSituPlace-state + insertion-state) + Position | AGTT23405 | |
| Deletion | ‘-’ + Position | -5, -6, -7, -28271 | When converting variation states into mutations, consecutive deletions should be merged. |

**Supplementary Table 4. Examples of different types of mutations**

| Reference position | 1 | 2 | 3 | 4 | 5 | 6 | 7 | 8 | 9 |
|---|---|---|---|---|---|---|---|---|---|
| Ancestor sequence | A | T | C | G | A | T | C | G | A |
| Derived sequence | A | T | G | - | - | T | CAA | G | A |
| Mutation type | | | SNV<br>(C3G) | Deletion<br>(GA4-) | | | Insertion<br>(C7CAA) | | |

**Supplementary Table 5. Simulation parameters for the three SARS-CoV-2 datasets**

| Parameter | Indel-free | Normal indel frequency[#] | High indel frequency[##] |
| --- | --- | --- | --- |
| Substitution model | GTR+F+G4 | GTR+F+G4 | GTR+F+G4 |
| GTR parameters | 0.2998/1.2711/0.1596/0.1958/3.9978 | 0.2893/1.2020/0.1512/0.1947/3.5334 | 0.2893/1.2020/0.1512/0.1947/3.5334 |
| Base frequencies | 0.2994/0.1830/0.1960/0.3215 | 0.2996/0.1830/0.1959/0.3215 | 0.2996/0.1830/0.1959/0.3215 |
| Gamma shape parameter | 0.1925 | 0.1850 | 0.1850 |
| Insertion frequency | - | 0.0232994 | 0.232994 |
| Deletion frequency | - | 0.036372 | 0.36372 |
| Reference sequence | | NC_045512 | |

[#] The normal-indel-frequency dataset is shown as an example. The command-line parameters used to simulate this dataset were as follows: iqtree --alisim iqtreeSimulate --root-seq $REF_FASTA,NC_045512 -t trueTree.nwk --seqtype DNA -m "GTR{0.2893/1.2020/0.1512/0.1947/3.5334}+F{0.2996/0.183/0.1959/0.3215}+G4{0.185}" --indel 0.0232994,0.036372

### We manually set the insertion and deletion frequencies to 10-fold higher than the originally inferred values (i.e., two values in the group of normal indel frequency). Other parameters remain unchanged.

**Supplementary Table 6. IQ-TREE branch parameters to generate ground-truth trees**

| Parameter | Evolutionary divergence | Num. of mutations<br>(Genome size: 29,903 bp) |
| --- | --- | --- |
| Minimum branch length | 0.000034 | 1 |
| Mean branch length | 0.0000602 | 1.8 |
| Maximum branch length | 0.0032773 | 98 |
